# Flicker-induced cortical excitability and visual discomfort in photosensitive epilepsy: a prospective EEG study

**DOI:** 10.64898/2026.12.01.26369285

**Authors:** Lili Timar, Roland Renzel, Julia Bothmann, Arnold Wilkins, Tena Dubcek, Lukas Imbach

## Abstract

Patients with photosensitive epilepsy (PSE) risk seizures from flickering light, yet triggering characteristics of everyday visual content (smartphones, streaming, gaming) remain understudied. We explored photoparoxysmal responses (PPR) and visual discomfort in PSE.

During EEG monitoring, healthy controls, PSE and non-PSE epilepsy patients viewed 15-Hz flickering uniform disks on a 65-inch TV, and rated discomfort. Disks (16°/23° diameter) alternated in chromaticity separation (red-green, red-blue, blue-green) and/or luminance, or size (0.9-30°).

PPRs occurred in 5/13 PSE patients with isoluminant and in 3/7 with luminance-modulated red-containing pairs with chromaticity separation (≥0.18), whereas achromatic luminance modulation (≥14%) and size (≥1.95°) elicited PPRs in one patient. In the most provocative condition, steady-state visual evoked potential (ssVEP) power, reflecting cortical excitability, was higher in responsive (≥1 PPR) than non-responsive PSE patients and rose more steeply with stimulus intensity than in other groups. In PSE, luminance modulation increased ssVEP power for red-blue, not red-green. ssVEP power increased before PPR onset and correlated with discomfort.

Chromaticity separation in red-containing pairs is a PSE-triggering factor, and the choice of opposing color influences sensitivity to luminance modulation. Rare PPRs to achromatic uniform-field flicker suggest revising preventative guidelines. Pre-onset ssVEP power and discomfort ratings may provide complementary objective and subjective risk indices.

## Introduction

Photosensitive epilepsy (PSE) is a reflex epilepsy in which seizures are induced by visual stimuli^1^. It is most prevalent in females, children and adolescents^1^, affecting 5% of all epilepsy patients^2^ or about 1 in 10,000 people across all ages^3^. Photosensitivity is characterized by the photoparoxysmal encephalographic response (PPR). These are epileptiform spikes and sharp waves that originate in the visual cortex and commonly propagate to other cortical areas. The PPR is proposed to arise from focal hypersynchronisation of the visual cortex leading to hyperexcitability of the region^4^. In PSE patients, this was demonstrated in previous studies by increased hemodynamic responses^5^, lower phosphine thresholds^6^, and altered functional connectivity with other areas^7,8^ in response to visual stimulation compared to healthy controls. Electroencephalogram (EEG) studies commonly use the steady-state visual evoked potentials (ssVEP), as a measure of visual cortex excitability. The ssVEP is a steady-state oscillatory response at the frequency of periodic visual stimulation which was found to have increased amplitudes in PSE patients^9^. Medical care for PSE includes anti-seizure medication and cross-polarized or tinted glasses, however prevention remains the best treatment^1^.

Therefore, guidelines such as the ITU-BT^10^ and WCAG^11^ or software like the Harding FPA^12^ aim to provide preventative standards for broadcast television and web content safety. These warn against flicker with >3 Hz temporal frequency, content with saturated red colors regardless of luminance, 20 cd/m^2^ luminance difference between flashing pairs, and stimuli taking up more than 25% of the screen (according to ITU-BT) or 25% of a 10° visual field ∼0.006 steradians (sr) (according to WCAG)^3,13^.

Of these parameters, temporal frequency has by far the strongest evidence base, due to the standard diagnostic procedure of intermittent photic stimulation (IPS) that varies white flash frequency systematically in every patient tested. Frequencies between 10 and 20 Hz are consistently the most provocative^7,14^ with some patients responding even at 5 Hz, hence the > 3 Hz cutoff.

The remaining parameters rest on a smaller body of work, much of which was conducted over 20 years ago^3,13,15^. Crucially, most of the evidence comes from patterned rather than flickering stimuli. The area criterion is mainly based on two studies with 19 patients combined, which related the probability of the PPR to the area of visual cortex stimulated by striped patterns^16^. For flickering stimuli the evidence is qualitative, where diffuse strobe light covering the whole retina^17^ and larger TV screens were found more provocative^18^ but without quantifying the relationship between flicker area and risk. Similarly, the luminance and contrast criteria stem form studies using striped patterns, involving nine^19^ and 13^20^ patients respectively. Binnie et al. in 2002, have modeled and translated these research studies onto flickering stimuli, which together with the studies above have laid the grounds for the guidelines still in place today^13,21^.

Color is the parameter that has been studied more directly with flickering stimuli. Early studies found deep red flicker with wavelengths around 700 nm as highly provocative^22,23^ and red-blue combinations as even more triggering than red alone^22,24^. Modulation depth of color was also proposed as an important factor. In a custom-built, full-field LED stimulator, Parra et al. showed that stepwise increase in the modulation depth of isoluminant color alterations raised the likelihood of a PPR, particularly in red-blue pairs^22^. Haigh et al. later reanalyzed these data points and showed that the number of PPRs increased with chromaticity separation of the flickering color pair in the Commission Internationale de L’éclairage (CIE) Uniform Chromaticity Scale diagram (UCS) 1976 space^25^. However, the relationship and chromaticity separation is yet to be prospectively manipulated in PSE patients or studied on a commercially available TV screen.

Data on achromatic luminance difference between flash states (modulation depth) is also scarce. To our knowledge, only one study has investigated modulation depth, using four levels at a single low maximum illuminance and found that white flicker provoked PPRs mainly at high modulation depths (≥ 75%)^22^. Similarly, little is known about the interaction of luminance and color. The few studies available showed that a luminance-matched achromatic version of red-blue sequence from the 1997 Pokémon episode, which triggered seizures in hundreds of children, evoked no PPRs whereas the chromatic version did in most patients^26^. A study by Shirakawa et al. showed that red-cyan flicker produced similar PPR rates whether the cyan was darker (16 cd/m^2^), equal to (20 cd/m^2^) or brighter (65 cd/m^2^) than the red^24^. Together these findings propose that color contributes to risk independently of luminance, although the relationship between the two has not been further tested.

Compared with PPRs, visual discomfort has been studied more extensively. Visual discomfort is defined as a physical feeling of discomfort elicited by visual stimuli, manifested in eye pain, headache, nausea, and distinct from finding the stimuli aesthetically unpleasant^27,28^. Uncomfortable visual stimuli evoke larger cortical responses, including an increase in hemodynamic response^29^, larger ssVEP amplitudes^30^, which together suggest that discomfort and PPRs may share a common basis of neuronal excitation. Consistently, parameters of striped patterns that generate discomfort in people with headaches and healthy individuals are similar to those that provoke PPR in PSE patients^31^. Visual discomfort also increases with field size^32^, and chromatic separation^25,29,33^. Additionally, for flickering stimuli, it peaks at epileptogenic temporal frequencies (9-18 Hz) and correlates positively with ssVEP power^30^ suggesting a common pathway for visual discomfort and PSE. Importantly, however, apart from a prior study^34^, visual discomfort has not been systematically assessed in PSE patients. It is therefore not well understood whether ratings of PSE patients differ from those of controls, or whether discomfort could serve as an indicator of stimuli that carry a PPR risk.

The present study was motivated by the limited evidence on flickering stimuli and by the substantial technological advances since the guidelines were drafted. A need for revision has also been highlighted by a recent analysis of gaps in the evidence^35^. Additionally, we aimed to assess visual discomfort in PSE patients. The goal was to test a large set of flickering stimuli with varying chromaticity separation, luminance modulation depth and field size and quantify their risk using cortical excitation EEG measures such as the PPR and ssVEP. Stimuli were presented on a commercially available TV screen representative of displays found in households today. Under EEG monitoring, PSE patients, non-PSE epilepsy patients (PWE) and healthy controls (HC) viewed flickering stimuli in which each visual parameter was varied systematically, and visual discomfort ratings were collected between. We hypothesized that PPRs will occur in PSE patients in response to moderate-to-high stimulus intensities across all stimulus conditions and that the ssVEP power would scale with stimulus intensity in all groups, with the highest values in PSE patients. Our analysis of visual discomfort ratings was exploratory, as no prior systematic evidence was available in PSE patients.

## Results

### Screening questionnaires

All participants were first tested for mild cognitive impairment with the Montreal Cognitive Assessment (MoCA)^36^ and for photophobia/visual discomfort with the 12-item Utah Photophobia Symptom Impact Scale (UPSIS-12)^37^. Patients in the PSE and PWE group additionally completed the 31-item Quality of Life with Epilepsy questionnaire^38^. Compared with Mann-Whitney U test and corrected for multiple comparisons using the Benjamini-Hochberg false discovery rate (FDR). Significant differences were only observed in the QOLIE-31 questionnaire where PSE patients had significantly higher scores than PWE (U = 37; p = 0.0276, rb = -0.53) (Figure 1F, Supplementary Table 1). All other comparisons were non-significant (p values > 0.06). This suggests the three groups were comparable on both the cognitive and the subjective visual discomfort levels, and that PSE patients participating in this study had higher quality of life than PWE.

**Figure 1.**
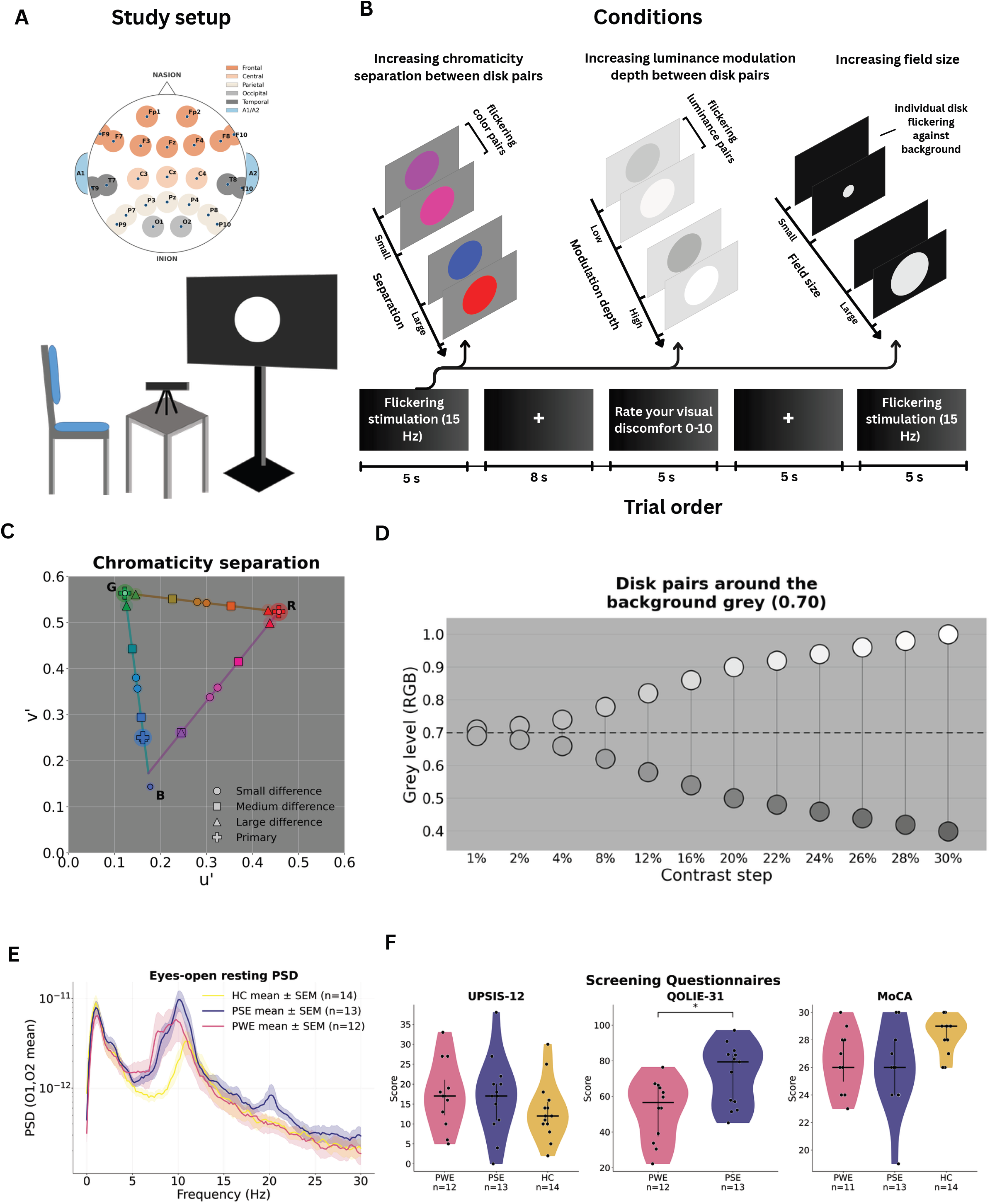
Experimental setup, baseline resting-state measurements, and screening questionnaires. **A.** Electrode localization and participant setup during visual stimulation**. B.** Trial order and the three main conditions, with example disk pairs or single disks illustrating what changed in each condition. Conditions comprised 12 trials, each consisting of 5s flicker followed by and intertrial interval and visual discomfort rating. **C.** Chromaticity values for each separation between red (R), green (G) and blue (B), plotted in the CIE 1976 u’v’ chromaticity diagram. RGB values represent the screen’s own primaries. The grey background corresponds to the screen’s background in this condition. **D.** Luminance values in the achromatic luminance modulation depth condition. The contrast step indicates the percentage change from the background’s luminance. The grey used in this condition as the background is shown as the background of the plot. **E.** Group average power spectral densities of eyes open (EO) resting state at occipital electrodes (O1, O2 averaged). Shaded areas indicate the standared error of the mean (SEM). **F.** Group comparisons of the screening questionnaires. Higher scores indicate (i) greater visual discomfort on the UPSIS-12, (ii) higher quality of life with epilepsy on the QOLIE-31, and (iii) better cognitive performance on the MoCA (scores ≥ 26 are considered normal). FDR corrected * p < .05, ** p < .01, *** p < .001.

### Photoparoxysmal response

The most direct EEG indicator of risk for the PSE patients is the observation of the PPR in response to a flickering stimulus. The first analysis therefore identified which trials elicited PPR, calculating power at occipital electrodes (O1, O2) in the 3-4 Hz band, where the response occurred. Trials with increased power in this band agreed with the PPR trials identified independently by an EEG specialist. Figure 1E shows that, on average, PSE patients had an elevated broadband resting power spectral density compared to HC and PWE. This agrees with a recent study reporting elevated broadband power during visual stimulation in people with migraine with aura, a condition with visual sensitivity, compared to HC^39^. Therefore, the PPR band power was baseline corrected to the participant-specific eyes open (EO) resting state period so that any elevated baseline activity would not inflate the values. In all conditions, the visual stimulus was shaped as a disk flickering at 15 Hz. Per condition, one single characteristic was varied, either size, luminance modulation depth or chromaticity separation, while everything else was held constant (Figure 1B). Later in the testing process, we introduced two new conditions, one to test the achromatic luminance modulation depth with a larger field size and one where both chromaticity separation and luminance modulation was varied to investigate the interaction between the two. These latter two conditions were tested on a smaller number of participants than the rest.

The condition inducing the most PPRs was the isoluminant chromaticity separation condition, in which the paired disks flickered against each other in blue-green (B-G), red-green (R-G) and red-blue (R-B) combinations, from small separation up to primary (i.e. maximal separation) (Figure 1C). The disk was kept 16.02° in diameter, above the suggested limit of 0.006 sr^11^ and all color pairs were at the same luminance (approx. 100 cd/m^2^). Five of 13 patients showed a PPR from medium chromaticity separation onward, in response to R-G or R-B pairs. No patient responded to B-G pairs at any separation level. This suggests that, to elicit a PPR, red must be one of the two opposing colors in a flickering pair combined with at least a medium chromaticity separation. Additionally, this confirms that R-G and not only R-B trials are highly provocative, and that from medium chromaticity separation onward, PPR appears in R-B and R-G pairs alike. The PPR power of the five responsive PSE patients is shown on Figure 2A left.

**Figure 2.**
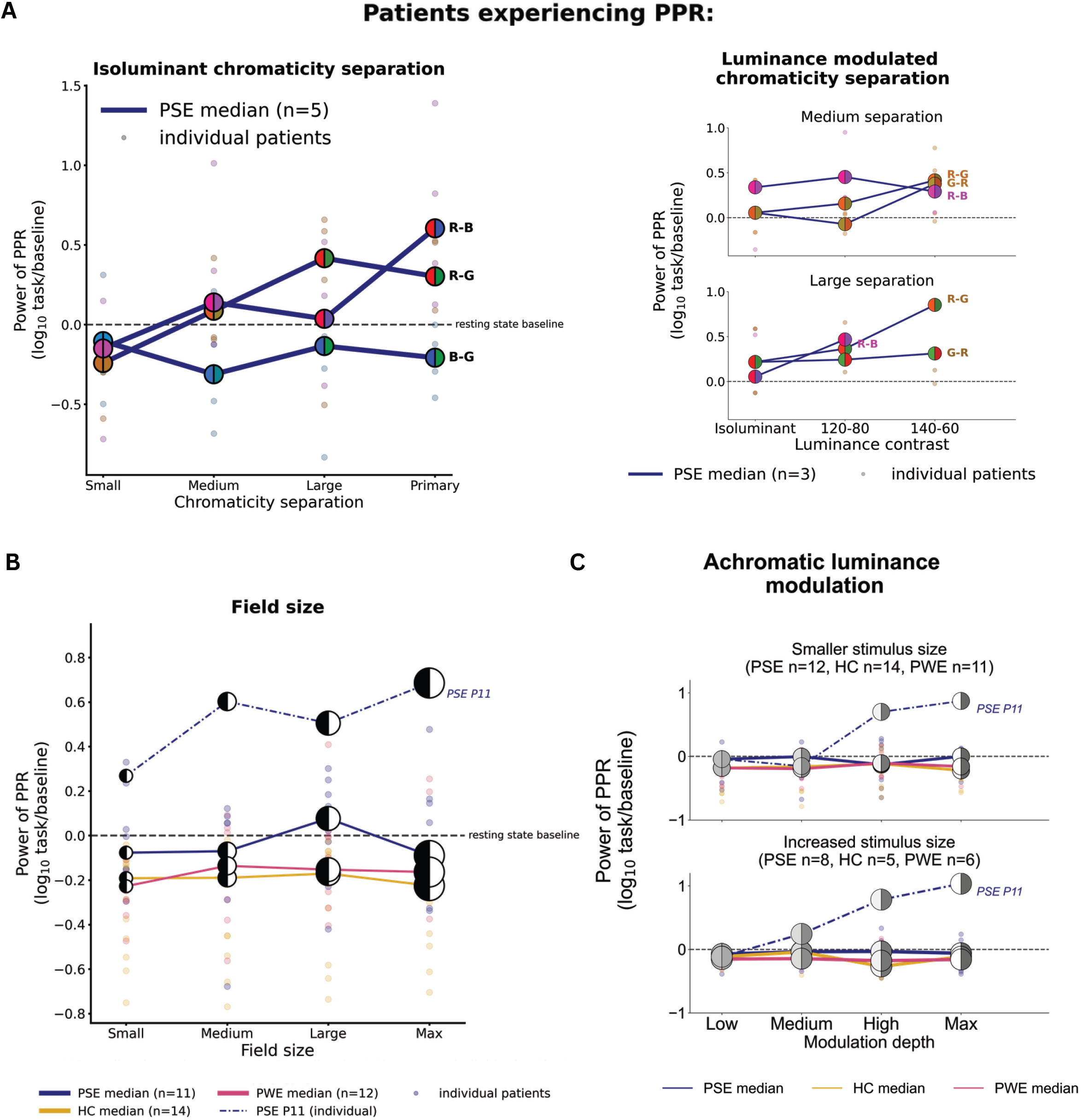
Photoparoxysmal response power. Photoparoxysmal response (PPR) power at occipital electrodes (O1, O2 averaged) in the 3-4 Hz band, baseline corrected to the 3-4 Hz band power of the eyes open (EO) resting state (log_10_ task/baseline). **A.** Median power per color pair, plotted only for patients with photosensitive epilepsy (PSE) who showed PPR in reponse to at least one trial of the condition. **(Left)** PPR power shown in the isoluminant chromaticity condition for red-green (R-G), red-blue (R-B) and blue-green (B-G) trials. **(Right)** PPR power in the three patients who showed PPR in response to at least one trial in the luminance modulated chromaticity condition, alongside their PPR power in the isoluminant chromaticity condition. The first letter in the colorpair e.g. R in R-B, was the brighter color of the two and started the flicker. Green-red (G-R) trials, in which green was brighter and started the flickering are plotted against the isoluminant R-G trials. Dots represent individual patients. **B.** Median group PPR power plotted in all groups for the field size condition, with the one PSE patient who experienced PPRs plotted separately. **C.** Median group power plotted in all groups for the two achromatic conditions. **(Top)** Stimulus size kept at the same size as in the chromatic conditions (16.2° in diameter). **(Bottom)** Stimulus size increased to 23.84° in diameter.

Luminance modulation was then tested in chromatic trials that proved provocative when isoluminant. These trials included R-G and R-B pairs at medium and large chromaticity separations, with luminance modulated at two levels. At the first level, one color of the pair was set to 120 cd/m^2^ and the other to 80 cd/m^2^ (120-80 cd/m^2^), while at the second level, one was set to 140 cd/m^2^ and the other to 60 cd/m^2^ (140-60 cd/m^2^). Red and green were each tested as the brighter color in R-G pairs (R-G and G-R), whereas in R-B pairs red was always the brighter color, as the screen could no produce blue at the required luminance. Three of seven patients showed a PPR (right plot of Figure 2A), two of whom showed no PPR in the isoluminant condition. Responses were most frequent when luminance modulation was applied to R-B pairs, which accounted for seven of the 12 PPR-inducing trials, whereas R-G and G-R accounted for three and two trials respectively. Color pairs are therefore not equally affected by luminance modulation, which points to a relationship between luminance and chromaticity.

Interestingly with achromatic stimuli, despite their greater luminance modulation depth than in the chromatic condition, only one patient (PSE 11) responded. Enlarging the size (from 16.02° to 23.84°) in this condition, did not affect more patients, but it did lower the PPR threshold of PSE 11. PPR power for all patients, PSE 11 marked separately, is shown on Figure 2C. Luminance modulation thus appeared more provocative in chromatic than in achromatic stimuli.

Similarly, increasing the field size of a white disk on a black background was not PPR inducing except in one patient, PSE 11 (Figure 2B). Field size ranged from 0.9° to 30° in this condition. All disks above 5° exceeded 25% of a 10° visual field, the limit proposed by WCAG guidelines^11^ and the last two disks (25.2° and 30.4° in diameter) exceeded 25% of the entire screen area threshold proposed by ITU-BT^10^. The luminance difference of approximately 350 cd/m^2^ likewise exceeds the recommended maximum. Nevertheless, these stimuli proved to be low risk in our sample. Overall, field size and achromatic luminance modulation carried much lower risk than the guidelines predict. This is surprising, but it may be because the guideline limits for flicker were derived from studies of patterned stimuli rather than tested with diffuse flickering stimuli directly.

### ssVEP in the pre-PPR onset window in PSE patients

Next, we investigated the period preceding the PPR onset in all trials where PPR was observed. Previous studies have reported increased ss(VEP) amplitudes in PSE patients, taken to reflect an highly excitable visual cortex^9,40^. The ssVEP oscillates at the same frequency as the stimulus and therefore appears in the EEG spectrum as peaks at the stimulation frequency (the fundamental) and its harmonics. Parra et al. showed that trials evolving into a PPR are preceded by increasingly phase-locked harmonic oscillations to the stimuli, while trials without PPR did not^41^. However, whether ssVEP power changes in the period leading up to a PPR is largely unknown. We hypothesized that a rise in ssVEP power, reflecting over-excitation, precedes the PPR, which could shift the visual cortex into generating the PPR.

To test this hypothesis, ssVEP power was calculated by summing the power at occipital electrodes together at the fundamental (15 Hz) and harmonic frequencies (30 and 45 Hz)^42^. We then selected PPR-positive (PPR+) trials from the isoluminant chromaticity condition and analyzed the window from 0.4 s after stimulus onset until PPR onset. The 0.4 s cut-off was chosen to allow the ssVEP to reach a steady-sate^43^ and to avoid wavelet edge effects. Figure 3A shows the responses of three exemplary patients in the same trial type, where ssVEP and PPR power are plotted from trial onset (0 s), and the PPR onset marked by the red line. The corresponding time-frequency heatmaps are shown above. We then compared the ssVEP power from this window of PPR+ with PPR-negative (PPR-) trials of the same color pair at a different chromaticity separation in the same patient. Pre-onset power at ssVEP was higher in PPR+ trials than their respective PPR- trials. The differences were expressed as the ration of medians, PPR+ over PPR-, per patient per color pair all together eight ratios (median ration 2.73, 8/8 cells).

**Figure 3.**
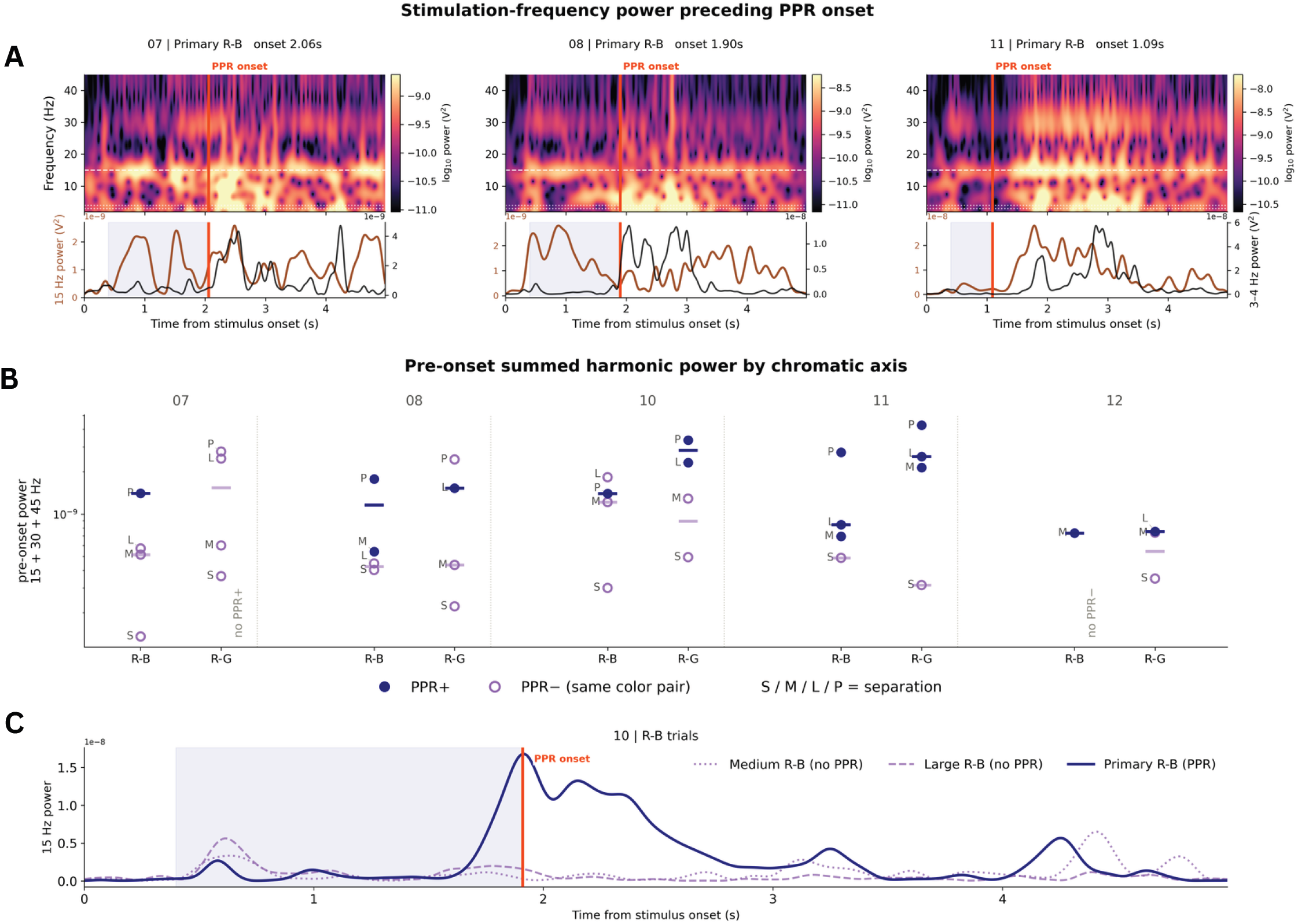
Steady-state visual evoked potentials (ssVEPs) prior to PPR onset in 5 patients. **A.** PPR and ssVEP power are shown in response to the same trial in three example patients. **(Top)** Time-frequency heatmap of raw power, lighter colors indicate higher power. The red line indicates PPR onset, the white dotted line marks the 15 Hz stimulation frequency, and the two fainter dotted lines mark the 3-4 Hz band. The heatmap is aligned in time with the power time course below, where 0 s marks flicker onset. **(Bottom)** Raw, uncorrected 15Hz (brown) and PPR (black) power over the 5 s stimulation period, with the red line marking PPR onset. The shaded area shows the pre-PPR window, which always starts from 0.4 s after stimulus onset and ends at PPR onset. PPR onset times (ms) are marked per patient at the top of each panel. **B.** ssVEP power at the stimulation freqeuncy and its harmonics (15, 30 and 45 Hz), plotted separately for R-B and R-G trials per patient. Filled blue circles mark trials with a PPR (PPR+), empty purple circles mark trials without a PPR (PPR-), and horizontal lines mark trial ssVEP power medians. The separation level of each trial is labeled next to its dot, S (small), M (medium), L (large), P (primary). **C.** 15 Hz power in the R-B trials for an example patient, comparing the ssVEP power in PPR- trials to the single PPR + trial, which shows a large, rapid power increase immediately before PPR onset.

The difference was not broadband increase. Over the same windows, the ratio was 0.67 at 2-4 Hz, 1-17 at 4-8 Hz and 1.19 at 20-22 Hz, against 2.73 at the ssVEP band. Significance was tested with a permutation test, which showed that pre-onset power at ssVEP band was significantly higher in PPR+ trials compared to their respective PPR- trials (p = 0.012). The pre-patient PPR+ and PPR- trials and their medians are shown on Figure 3B. For PSE 10, the PPR+ power did not exceed that of one of the comparison R-B trials. This was due to the median in this trial not being able to reflect the rapid rise following a period of less elevated ssVEP activity. The difference in evolution of PSE 10’s ssVEP power in the PPR+ trial and the PPR- trials is shown on Figure 3C. In two patients, R-B trials showed lower ssVEP power than R-G trials, indicating that R-G stimuli elicit stronger ssVEP in PPR- trials than R-B trials in PPR+ ones.

Taken together, the period preceding a PPR shows elevated ssVEP power compared with trials in which no PPR occurred. Because PPR- comparison trials differed in chromaticity separation, part of this difference may reflect stimulus strength. However, the band-specific nature of the increase is consistent with elevated ssVEP activity preceding PPR onset. This supports the view that increased cortical excitability drives the visual cortex towards a PPR and may be used as a qualitative PPR propensity measure. Interestingly, the threshold for this transition appears to differ between color pairs, it being higher for R-G than for R-B.

### ssVEP responses in the whole trial in all groups

We then analyzed ssVEP power over entire trials, across all conditions and participants. Occipital ssVEP power at the stimulation frequency and its harmonics was first baseline corrected to the EO resting state and then summed. The baseline correction was done to avoid inflated values caused by the higher broadband activity already present at rest in PSE. The aim was to understand how ssVEP power differs between groups, and whether it tracks stimulus intensity differently between groups. We therefore modelled ssVEP responses in PSE patients and in two control groups, HC and PWE. PSE patients were divided between PSE patients who showed a PPR and those who showed none. Those showing at least one PPR in any condition over the same recording session, were classified as responsive and those showing none as a non-responsive. Because the color pairs appeared to behave differently, isoluminant chromaticity trials were analyzed separately for R-G and R-B pairs in all participants. All reported p values, except those of the omnibus tests, were corrected for multiple comparisons using FDR within each condition and family of comparisons.

With a mixed-effects model, we first examined overall ssVEP power between HC, PWE, responsive and non-responsive PSE independently of stimulus intensity. Hence, the model only considered the intercept, which reflects each participant’s average ssVEP power across trials. This allowed us to map out whether responsive patients in general have higher ssVEP power than the others. Omnibus tests showed that ssVEP power differed significantly between groups in the isoluminant chromaticity condition (LR = 31.59, df = 7, p < 0.001) and the field size condition (LR = 7.85, df = 3, p = 0.049). Post-hoc between group permutation tests showed higher power in responsive than non-responsive patients for field size (z = 2.712, p = 0.030) and isoluminant chromaticity separation (R-G: z = 2.751, p = 0.030; R-B: z = 2.518, p = 0.030), marked by the black significance stars in Figure 4A. Responsive patients also tended to show higher ssVEP power than PWE and HC, although these differences were not significant.

**Figure 4.**
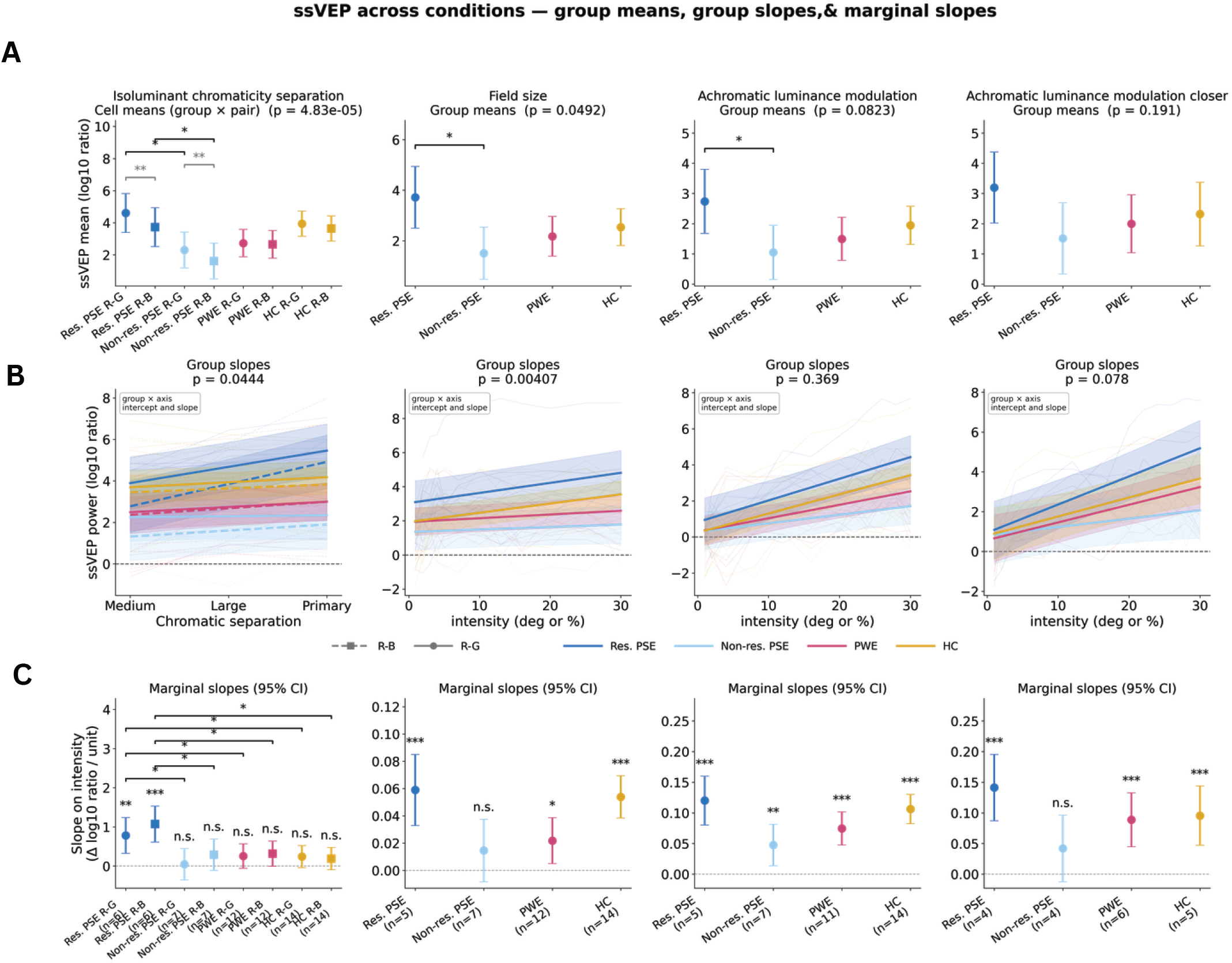
ssVEP characteristics over entire trials and all groups. ssVEP power is expressed as the sum of baseline corrected log_10_(task/baseline) power at 15, 30 and 45 Hz. **A.** Overall ssVEP power per condition, compared between healthy controls (HC), non-photosensitive epilepsy patients (PWE), photosensitive epilepsy patients (PSE) grouped into responsive (at least one PPR evoked in the respective condition) and non-responsive (no PPRs evoked in any of the trials) patients. Points show model estimated group means with 95% confidence intervals. Omnibus test results are given in the title of each condition’s plot. Significant post hoc between group differences are marked with black stars, and within group differences with grey stars. Within group differences could only be assessed in the isoluminant chromaticity condition, where R-G and R-B trials were treated separately for the same participants. **B.** The plot shows the slope of the ssVEP power against stimulus intensity, estimating how steeply power incrases with stimulus strength. Omnibus test results (group x intensity interaction) are given in the title of each condition’s plot. Model estimated group slopes are shown as solid lines (dashed for R-B), with shaded ares indicating 95% confidence intervals and faint lines show individual patients’ observed values across intensitiy levels. **C.** Estimated slopes per group with 95% confidence intervals. Significant post hoc between group comparisons are marked with black stars and connecting lines, while withing patient comparisons with grey stars. Stars or n.s. (not significant) above each group directly indicate whether its slope differs from 0. FDR corrected * p < .05, ** p < .01, *** p < .001.

Post-hoc within group comparisons for R-B and R-G pairs, marked by gray significance stars in Figure 4A, revealed that ssVEP power was also higher for R-G than R-B in responsive patients (z = 3.190, p = 0.006) and in non-responsive patients (z = 2.387, p = 0.009). This indicates elevated ssVEP power in R-G relative to R-B across the PSE group, consistent with the findings of the pre-PPR onset analysis. Taken together, responsive PSE patients showed generally higher ssVEP power than non-responsive patients across conditions, including those in which no PPRs occurred. This points to a generally elevated ssVEP power in responsive patients, and the lower ssVEP power in non-responsive patients could explain why they showed no PPRs in any condition on the day of testing. For more statistical data, see Supplementary Table 2.

However, average power alone does not capture how responses change as stimuli become more intense. The second model therefore included the interaction between stimulus intensity (chromaticity separation, field size, luminance modulation depth) and group. This estimates, for each group, the slope of ssVEP power against stimulus intensity, i.e. how steeply power rises as the stimulus becomes stronger. The omnibus test was once again significant for the isoluminant chromaticity condition (LR = 14.41, df = 7, p = 0.044) and the field size condition (LR = 13.28, df = 13.28, p = 0.004).

In the isoluminant chromaticity condition, responsive patients showed steeper slopes than other groups. For R-B pairs, their slopes were steeper than in HC (z = 3.208, p = 0.018) and PWE (z = 2.642, p = 0.048) and marginally for non-responsive patients (z = 2.517, p = 0.050). Similarly, for R-G responsive patients had a significantly increased slope compared to HC (z = 1.971, p = 0.048), PWE (z = 1.872, p = 0.048) and non-responsive patients (z = 2.383, p = 0.018). In the remaining conditions a similar trend was observed but did not survive correction for multiple comparisons (field size, responsive vs. non-responsive: z = 2.507, p = 0.054; responsive vs. PWE: z = 2.350, p = 0.054; achromatic luminance modulation depth, original size, responsive vs. non-responsive: z = 2.717, p = 0.114; achromatic luminance modulation depth, larger size, responsive vs. non-responsive: z = 2.538, p = 0.249). Together with the higher intercepts reported above, these results indicate that responsive patients not only had higher ssVEP power overall, but the power also increased more steeply with chromaticity separation than in the other groups. The visual cortex of responsive patients therefore appears more sensitive to increases in stimulus intensity. Figure 4B visualizes the slopes per group, with responsive patients showing the steepest rise, and Figure 4C shows the significant differences between groups (Supplementary Table 3). For each groups, we tested whether the group average slope was significantly different from zero (i.e. no effect of stimulus intensity on ssVEP power). This is shown in Figure 4C with above the dot plot significance stars. In the chromatic conditions this was only significant for responsive patients (R-G: p = 0.001; R-B: p < 0.001). For achromatic luminance modulation depth, all groups reached significance at the original field size (responsive: p < 0.001; non-responsive: p = 0.006; HC: p < 0.001; PWE: p < 0.001), whereas in the same condition with larger size only the non-responsive group did not (p = 0.131; all others p < 0.001). For field size, all groups except the non-responsive showed a significant slope (responsive p < 0.001; non-responsive p = 0.211; HC p < 0.001; PWE p = 0.011) (Supplementary Table 4). Thus, ssVEP power increased with achromatic luminance modulation depth and field size in most groups, including HCs. In contrast, increasing chromaticity separation raised ssVEP power only in responsive PSE patients.

Finally, a separate model was fitted for the luminance modulated chromaticity separation condition to investigate possible interaction effects between the two. Due to lower patient numbers in this condition, the PSE group was not separated to responsive and non-responsive. The color pairs (R-G and R-B) were tested separately taking ssVEP power in the isoluminant and luminance modulated (120-80 and 140-60 cd/m^2^) trials per patient. Testing for an interaction between chromaticity separation and luminance modulation within each group revealed no effect (PSE: LR = 1.35, df = 2, p = 0.510; PWE: LR = 2.75, df = 2, p = 0.254; HC: LR = 2.14, p = 0.342). This suggests that, in this sample, chromaticity separation and modulation of luminance contribute independently to ssVEP power. However, a significant interaction between luminance modulation and color pair was revealed in PSE patients (LR = 8.41, df = 2, p = 0.015) and in HC (LR = 6.81, df = 2, p = 0.033), but not in PWE (LR = 2.00, df = 2, p = 0.369). In PSE patients the main effect of luminance modulation was significant for R-B (LR =9.5, df = 2, p = 0.017), but not for R-G (LR = 2.07, df = 2, p=0.355). Although in HC, the interaction was significant, no significant main effects were found (R-B: LR = 3.18, df = 2, p = 0.204; R-G: LR = 5.89, df = 2, p = 0.105). This is shown in Figure 5. At isoluminance, the R-G and G-R conditions differed only in the phase of the alternation, and no separate isoluminant G-R trial was recorded. The pair x luminance interaction model was therefore fitted on R-G and R-B trials only, to avoid double entering the same isoluminant observations into the model. Since the R-G and G-R are the same chromatic pair, differing only in which member carries the higher luminance, the two were compared directly within patient at each matched separation and modulation depth. No cell showed a consistent direction effect in any group (all p ≥ 0.109, Wilcoxon signed-rank). ssVEP power therefore showed no evidence of depending on which member of the R-G pair was brighter.

**Figure 5.**
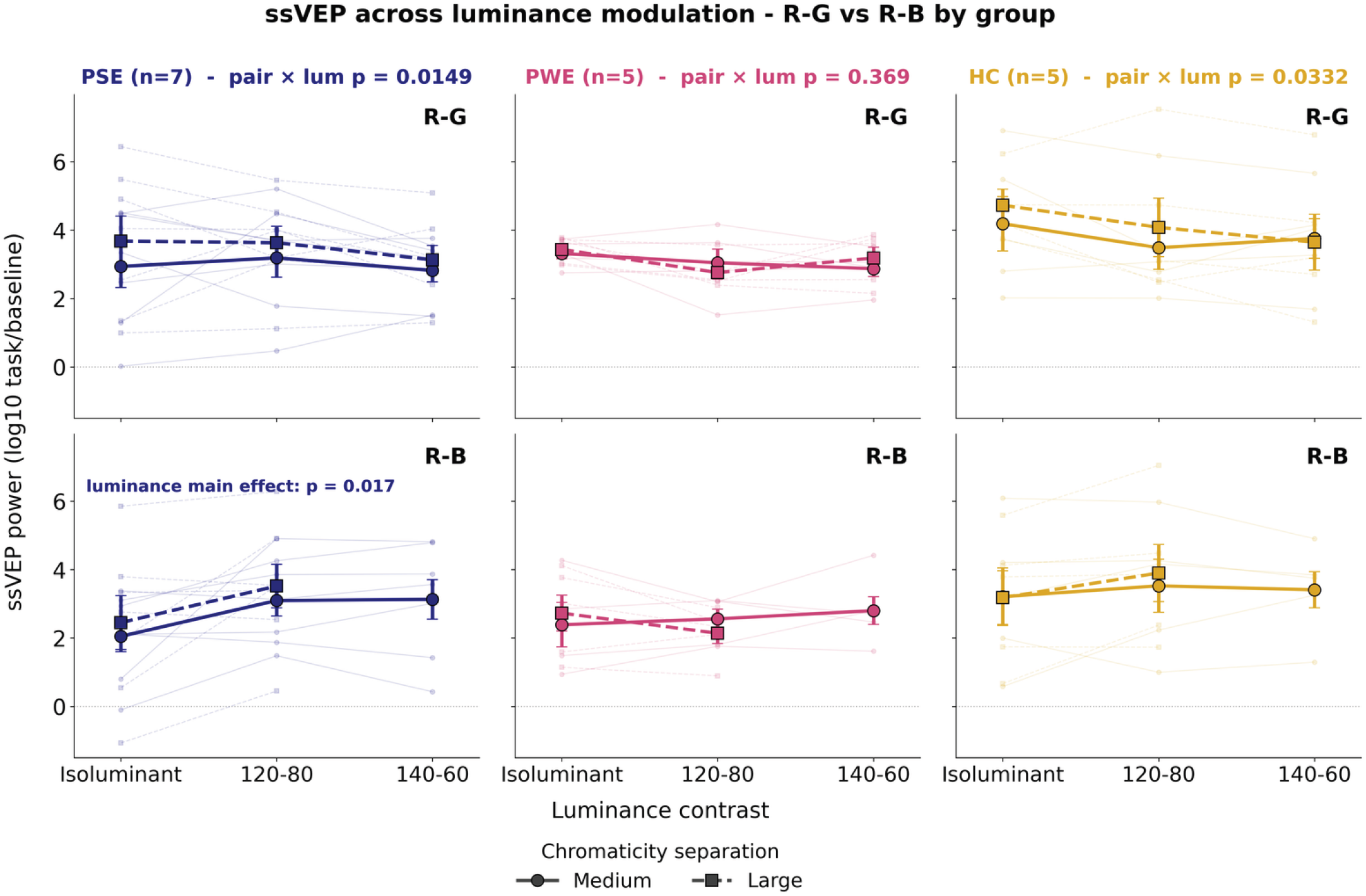
ssVEP characteristics over the entire trial in the luminance modulated chromaticity condition. ssVEP power expressed as the sum of baseline corrected log_10_(task/baseline) power at 15, 30 and 45 Hz, is plotted separately for R-G **(top)** and R-B **(bottom)** trials. Each group is plotted independently (columns), with medium (solid lines, circles) and large (dashed lines, squares) chromaticity separation shown separately across isoluminant, 120-80 and 140-60 cd/m^2^ luminance modulation. Bold lines show group means ± SEM, and faint lines show individuals. The color pair x luminance interaction results are given in the title of each column and apply to both R-G and R-B trials. Significant main effects are reported, in the corresponding panel as FDR corrected p values. No large separation R-B trial was presented at 140-60 cd/m^2^, as it could not be produced within the display gamut. * p < .05, ** p < .01, *** p < .001.

Because two color pairs (medium R-B and large R-G) did not reach their intended chromaticity separation at 140/60 cd/m^2^ (see Methods), luminance modulation was partly confounded with chromaticity separation at this level. To test whether this affected the results, we performed a sensitivity analysis in which the measured chromaticity separation (Δ u’ v’) of each stimulus was entered as a continuous predictor. All conclusions remained unchanged (Supplementary Analysis 3). Luminance modulation therefore appears to affect R-B pairs specifically in PSE patients. This agrees with the observational finding that luminance modulated R-B pairs elicited more PPRs than R-G did.

### Visual discomfort and correlation

In addition to the objective measures of cortical excitation, we collected visual discomfort ratings. These served firstly, to understand how PSE patients assess their own subjective discomfort, and secondly, to measure discomfort in response to a wide range of flicker characteristics in both healthy and epileptic populations. Hence, after each trial, participants were asked to rate their visual discomfort between 0 and 10 (0 = no discomfort at all, 10 = the most extreme visual discomfort imaginable). In this analysis, once again, the PSE group was separated based on responsiveness levels.

Subjective visual discomfort ratings rose with stimulus intensity, mirroring the ssVEP power in all groups. Figure 6 shows group median ssVEP power (top row) and group median visual discomfort ratings (middle row). Growing field size and achromatic luminance modulation depth increased visual discomfort in every group. Chromaticity separation increased discomfort in all color pairs, although this increase appeared more pronounced for R-B and R-G than for B-G. Subject-level spearman tests revealed significant positive correlations between ssVEP power and discomfort ratings in nearly all groups and conditions, with the exception of the luminance modulated chromaticity separation condition. Subject level correlations are shown in Figure 6 (bottom row). Population level correlation was significantly positive with the exceptions of PWE in the field size condition (PWE r = 0.16, p = 0.062) and responsive PSE patients in the achromatic luminance modulation condition at closer distance (r = 0.19, p = 0.191). However, field size (responsive r = 0.36, p = 0.010; non-responsive r = 0.28, p = 0.015; HC r = 0.30, p < 0.001), isoluminant chromaticity separation (responsive r = 0.49, p < 0.001; non-responsive r = 0.43, p < 0.001; HC r = 0.40, p < 0.001; PWE r = 0.36, p < 0.001), achromatic luminance modulation at the standard distance (responsive r = 0.33, p = 0.016; non-responsive r = 0.23, p = 0.039; HC r = 0.49, p < 0.001; PWE r = 0.22, p = 0.016) and at the closer distance (non-responsive r = 0.57, p < 0.001; HC r = 0.45, p < 0.001; PWE r = 0.38, p = 0.001) all showed significantly positive correlations. In the luminance modulated chromaticity separation condition, only HC reached significant correlation and the responsive group showed a trend towards a positive correlation (responsive r =0.22, p =0.301; non-responsive r =0.05, p =0.72; HC r =0.50, p < 0.001; PWE r =-0.18, p =0.301).

**Figure 6.**
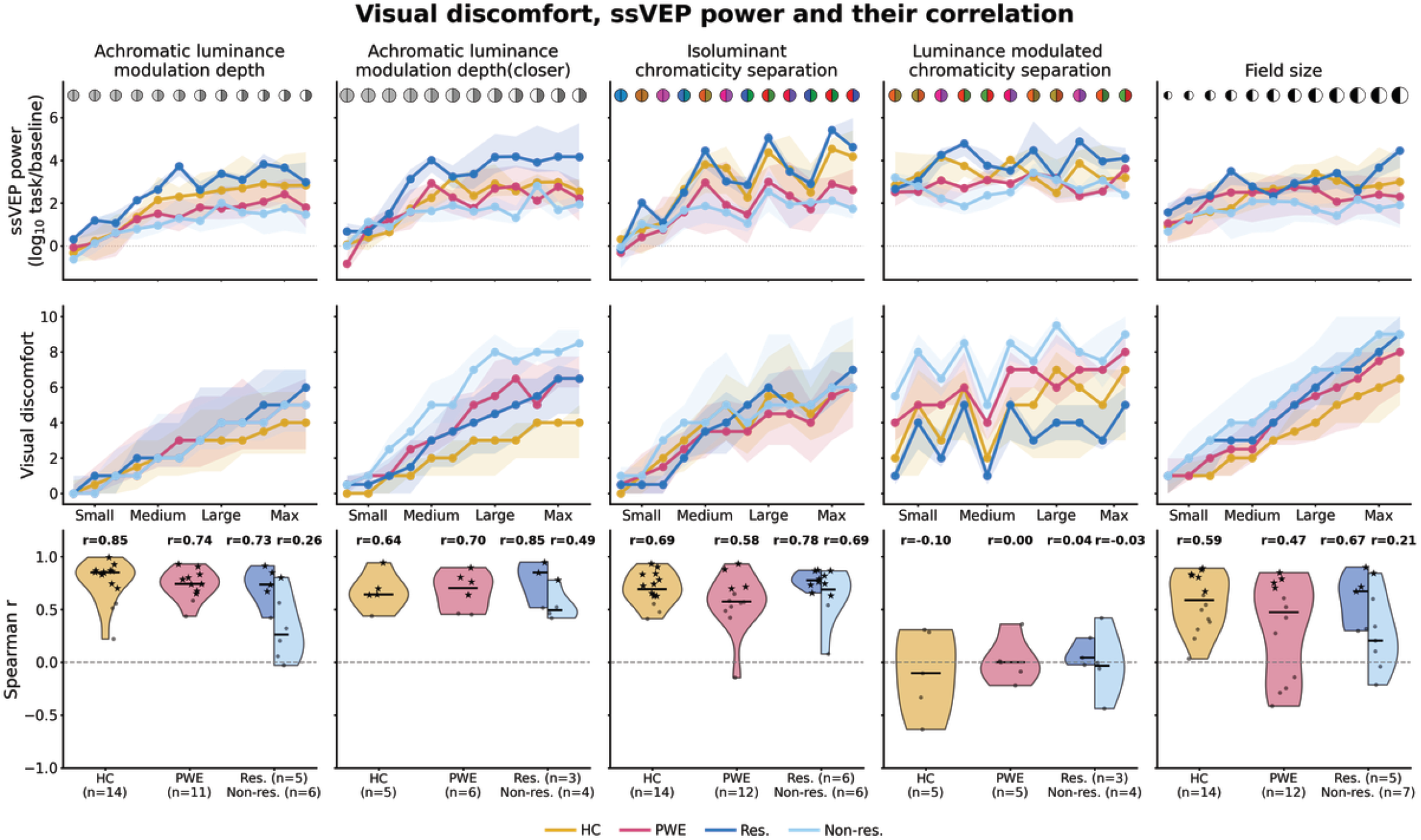
Relationship between visual discomfort and ssVEP power. (Top) Median ssVEP power per group and condition. The x axis shows trials grouped into 4 intensity levels per condition. Individual trials are illustrated by disks above the plot. The split in each disk indicates the two alternating flicker states. **(Middle)** Median visual discomfort ratings per group and condition. **(Bottom)** Subject level spearman correlations between ssVEP power and visual discomfort ratings, per group and condition. Each dot represents one individual, with stars marking individuals whose correlation was significant. The y axis shows spearman’s *r*, indicating the direction and strength of each correlation, including non-significant trends. Violin plots show distribution per group, with the group median *r* marked by a thick black line and its value given above each violin.

Subjective ratings therefore track objective measures of discomfort across groups, consistent with a previous study^30^. Although this has not previously been characterized in PSE patients, the results indicate that PSE patients rate their discomfort in a way that follows stimulus intensity and ssVEP power. Given that ssVEP power increased in the period immediately preceding a PPR, such ratings may carry information about provocation risk.

## Discussion

The current study tested 15Hz flickering stimuli on a commercial TV screen with the aim to define dynamic visual characteristics that pose risk for PSE patients. Under EEG monitoring, we assessed PSE-related cortical responses such as the PPR and the ssVEP along with subjective visual discomfort in PSE patients, HC and PWE. Most PPRs were observed in response to red containing pairs (R-G, R-B) from medium chromaticity separation onward. For PSE patients, R-B and R-G pairs carried a similar PPR risk but responded differently to luminance modulation, which increased ssVEP power for R-B pairs only. R-G pairs also tended to evoke higher ssVEP power than R-B pairs, suggesting that the visual system processes the two pairs differently. Achromatic diffuse flicker despite greatly exceeding guideline limits, were low risk as they elicited PPR in one PSE patient only. Our study proposes both an objective and subjective marker of PPR risk in susceptible patients. Firstly, the ssVEP, which increased significantly in the trials preceding a PPR compared to those without one, suggesting it may serve as an early marker of PPR risk. Secondly, ssVEP power correlated with visual discomfort in all groups, a link that is particularly relevant for PSE patients, for whom discomfort could serve as a warning sign of increased risk.

Most PSE patients showed a PPR in response to the isoluminant chromatic flicker, for R-B and R-G pairs, from medium chromaticity separation onward. In our sample, isoluminant R-G and R-B were about equally provocative (7 and 8 PPR respectively), suggesting that R-G flicker carries a risk comparable to R-B. For these pairs, chromaticity separation proved to be a key factor, as no PPRs occurred at small separations (∼0.03). In contrast, B-G pairs evoked no PPR activity, and visual discomfort was lowest for this pair too. R-B flicker is well known to be provocative^22–24^ since this color pair sequence infamously triggered seizures during a Pokémon episode broadcast in Japan in 1997. The epileptogenic potential of R-G was more debated, as stationary isoluminant R-G patterns did not evoke epileptiform activity in PSE patients^4,44^. In later flicker studies, R-G was found provocative, but somewhat less than R-B^22^. The role of chromaticity separation has also been previously examined but only retrospectively by Haigh et al.^25^. This study computed the chromaticity separation of the four color pairs used by Parra et al.^22^ and related it to their PPR counts. In this analysis, each pair contributed a single separation value, so color pair and separation could not be distinguished, and separation was proposed to drive cortical excitation independently of hue^25,29^. By varying separation within each pair, we show that this is not the case as B-G reached separations comparable to R-G without provoking a single PPR, consistent with B-G being the least provocative pair in Parra et al.’s study^22^. This dependence of chromaticity separation on color pairs can also be explained physiologically. Color signals from the three cone types (L, M and S) are carried by two opponent mechanisms, one comparing L- with M-cone signals (L-M), often referred to as the red-green mechanism, and one comparing S- with combined L- and M-cone signals (S-(L+M)), the blue-yellow mechanism^45,46^. Both red containing pairs strongly modulate the L-M mechanism, whereas B-G modulates mainly the S-cone mechanism, with little L-M change. Engaging the L-M cones was shown to evoke stronger responses in the early visual cortex (V1)^47–49^, which may explain why B-G did not provoke a single PPR despite chromaticity separations comparable to R-G. Importantly, our results were obtained with a stimulus that was not full-field, and was presented on an OLED (Organic light-emitting diode) consumer TV to seated participants, a setting close to everyday viewing, unlike earlier studies using cathode-ray tube monitors^24^ or full-field custom LED displays^22^.

The color pairs containing red also differed in the ssVEP response they elicited. In responsive PSE patients, ssVEP power was higher for R-G than R-B, despite similar levels of chromaticity separation. High responses to R-G chromatic contrast in PSE have been reported before, with larger VEPs observed in patients than in controls, with normal response saturation^50^. Haigh et al. likewise found greater alpha suppression to R-G than to R-B or B-G gratings in healthy observers, which they attributed to the higher luminance of their R-G stimuli^25^. As our stimuli were near-isoluminant, luminance is unlikely to explain the difference here. Instead, we propose that responses to R-B having lower overall power likely reflect how its chromatic signals combine in the phase-locked response, rather than a weaker cortical drive. In humans, cortical responses to S-cone modulation are weaker and slower than to L-M modulation at matched cone contrast^51,52^, and in V1, responsiveness to S-cone, but not to L-M modulation declines with increasing temporal frequency^48^. While both pairs share strong L-M modulation, R-B additionally engages the S-cone mechanism. The slower S-cone component may therefore have added inefficiently to the L-M driven responses of R-B in the phase-locked ssVEP.

A clear dissociation between R-G and R-B emerged when luminance modulation was added. R-B pairs accounted for most PPRs in this condition (7 in 12 PPR trials), including in two patients who had not responded to isoluminance. Consistently, luminance modulation had a significant main effect on the ssVEP power only for R-B but not for R-G pairs in PSE patients. For R-G pairs, we additionally examined whether provocativeness depends on which color is higher in luminance, but ssVEP power was similar regardless of whether R or G was the brighter color. This agrees with previous findings in healthy observers that reddish and greenish stimuli add up similarly with luminance, and that color and luminance signals interact rather than simply adding up^53^. Previous studies in PSE patients have mostly examined chromatic and luminance flicker separately^22,54^. The one study combining them kept a low red luminance constant while varying the luminance of the opposing cyan (16, 20, 65 cd/m^2^) and found no difference in PPR counts, which the authors attributed to the low overall luminance^24^. In our study, testing at higher luminance and using ssVEP power as continuous measure revealed that, in PSE patients, the effect of luminance modulation on ssVEP power depended on the color pair. Higher luminance modulation significantly increased ssVEP power for R-B pairs, but not for R-G pairs. The lack of ssVEP power change in response to luminance modulated R-G may be due to saturation of the response since it was high already, and the luminance modulation may not have been great enough for it to take effect. The HC group showed a similar dependence on color pair, but in contrast to PSE patients, luminance modulation did not significantly increase ssVEP power for either pair on its own. Together, our results suggest that R-G responses are high but stable, whereas R-B responses are lower but more readily amplified by luminance contrast, underscoring the need to study chromatic and luminance modulation in combination when assessing photosensitivity risk.

Achromatic flicker provoked PPRs in only one PSE patient, although its luminance modulation was large. The disks had an average luminance of approximately 185 cd/m^2^ with a difference of up to 160 cd/m^2^ (approximately 43% Michelson contrast (Lmax-Lmin)/(Lmax+Lmin)), far above the 20 cd/m^2^ guideline limit^10^. The condition did not become more provocative even with an increased disk size (16.02° to 23.84°). The luminance modulated color pairs (mean 100 cd/m^2^, differences of 40 and 80 cd/m^2^) had comparable relative and smaller absolute modulation, yet provoked PPRs. Luminance modulation was therefore more effective when combined with chromatic modulation than on its own. This confirms Harding & Fylan’s^20^ finding that a R-B cartoon sequence containing both chromatic and luminance modulation provoked PPRs in seven of eight patients, whereas a luminance-matched achromatic version triggered none. In our study, however, we tested several luminance levels up to high contrast. This showed that chromatic stimuli carry a higher risk than achromatic stimuli not only at comparable luminance modulation, but even when the achromatic stimuli had considerably higher luminance modulation. Importantly, our isoluminant chromatic flicker was already highly provocative on its own, as shown in previous paragraphs. A functional MRI study from Gentile et al. using uniform flicker in HC found that, within 5° of the visual field, V1 responses to isoluminant chromatic (L-M) modulation at only 8% cone contrast were comparable to responses to achromatic modulation at 90% contrast^47^. Hence, achromatic flickers may require a much larger change in cone excitation to drive V1 to the same degree, meaning that, relative to cone contrast, V1 responds considerably more strongly to chromatic than achromatic flicker, at least in diffuse unstructured fields. Chromatic signals also tended to increase more than achromatic signals between the lateral geniculate nucleus and V1^47^. Chromatic flickering thus drives the visual cortex strongly even at low cone contrast, which may explain why luminance modulation became provocative when combined with chromatic modulation but rarely when achromatic.

Achromatic flicker, such as the intermittent photic stimulation (IPS), on its own can be highly provocative but the luminance and contrast of our stimuli may not have been sufficiently high. This is consistent with the group median ssVEP power plateauing in all groups, including PSE responders, albeit at higher levels in the latter (Figure 6). This plateau may reflect intact contrast gain control for luminance at these contrast levels in PSE patients. Porciatti et al.^50^ found impaired luminance gain control in PSE for pattern reversal at 4-10 Hz, the range in which patterns are most epileptogenic, but not at 16-22 Hz. For flickering stimuli, the most provocative range is 10-20 Hz^7,14^, which includes our 15 Hz stimulation, so a comparable impairment might have been expected to affect our achromatic flicker. In their study however, the abnormality increased with contrast and was largest at the highest contrasts tested (up to 90%). Moreover, they used contrast-reversing gratings, which combine temporal modulation with spatial contrast across the entire stimulus. This may therefore produce abnormal responses at lower contrasts than uniform flicker. Supporting the need for higher modulation, Parra et al.^22^ found that white flicker provoked PPRs mainly at high modulation depths. Finally, our achromatic flicker reached a maximum of approximately 43% contrast, less than half the 90% at which achromatic flicker evoked V1 responses comparable to those of chromatic flicker in Gentile et al.^47^. We therefore hypothesize that our achromatic modulation remained within the range in which responses are still regulated, and that higher contrast would be required to provoke PPRs.

Increasing the size of a white disk flickering against a black background was likewise low-risk, eliciting PPRs in only one patient. Group median results show that the ssVEP power increased with field size in all groups, as expected^55^, until in most groups it plateaued at larger sizes, consistent with response saturation (Figure 6). In responsive PSE patients, however, it rose more steeply at the largest sizes. This pattern persisted when the one patient (11 PSE) with PPRs was excluded. Our stimuli thus may have produced subthreshold cortical activation that larger fields could have pushed beyond threshold. The low PPR rate is still somewhat surprising, as this condition most closely resembles the IPS used to diagnose PSE, and both the size and the contrast of the stimuli greatly exceeded guideline limits. However, the lamp we used to administer the IPS consists of arrays of individual LEDs, which may introduce spatial structure to the stimuli.

It is therefore not directly comparable to the uniform white disks on the TV screen, which lacked spatial structure. This is consistent with the finding that the IPS becomes more provocative when geometric patterns are placed onto the lamp^56^, and might explain the low number of PPRs caused by our white disks. Uniform flickering stimuli, however, have rarely been tested systematically, which makes it difficult to apply field size limits translated from patterned stimuli^21,35^. For static patterns, large, high-contrast gratings are most provocative^44,57^. For these, spatial contrast covers the entire stimulus, so that a larger grating both recruits more neurons and increases the amount of spatial contrast falling on the retina. In our uniform disks, temporal contrast covered the whole area, and the spatial contrast between disk edges and background was confined to its edges. Against, the black surround, intraocular scatter may have increased the effective size of the white stimuli and blurred their edges thereby decreasing their spatial contrast. As reducing spatial contrast of photic stimulators was shown to reduce provocativeness^56^, this offers further explanation for the low risk of this condition. Additionally, the retinal area of provocation matters, as a study showed that IPS becomes even more provocative when its light is spread across the entire visual field^17^. Our largest disk, although far exceeding guideline limits, may therefore still have been too “small” and too uniform to recruit the critical extent of cortex for a PPR.

Beyond the PPR, cortical measures such as the ssVEP provided useful information on whether a stimulus poses risk for PSE patients. We highlight the ssVEP’s potential as objective warning sign for PPR onset. In our most provocative condition (isoluminant chromatic flicker), ssVEP power at occipital electrodes was significantly higher before PPR onset than in trials without a PPR in the same patient and color pair. Within the trials leading to a PPR, this increase was concentrated in the ssVEP band (the stimulation frequency and its harmonics) rather than reflecting a broadband change in power. This complements Parra et al.’s study, which showed that, during flickering trials, those evolving into a PPR are preceded by increasingly phase-locked harmonic oscillations, whereas trials without a PPR are not^41^. Increased broadband EEG variance and autocorrelation have also been reported before PPRs as early warning signs of an approaching transition^58^. Increased (ss)VEP amplitudes in PSE patients compared with HC^1,7,9,50^, were interpreted as a sign of focal hypersynchronization. This increase of ssVEP power, prior the PPR fits the view that PPR arises when the visual cortex is driven into an overexcitation it cannot inhibit^4^ which underlies the ssVEP as a candidate early marker of PPR. This may also be relevant since photosensitivity can vary between multiple test days, with medication, sleep and other factors^1^. Accordingly, our post-hoc definition of responsive and non-responsive PSE patients likely reflects their PPR risk at the time of testing rather than a fixed trait. A marker such as the ssVEP, therefore, may accurately capture the patient’s momentary susceptibility to visual stimuli.

Complementing this objective measure, subjective visual discomfort ratings also proved informative. Consistent with previous findings in HC^16,25,29,33,57,59^, we showed that discomfort increased with chromaticity separation, field size, and achromatic luminance modulation depth in all groups. Just as for PPR, the effect of chromaticity separation seems to be dependent on hue as ratings reflected lower discomfort elicited by B-G than red-containing pairs. No clear increase emerged in the luminance modulated chromaticity condition, likely because all its stimuli were uncomfortable without luminance modulation. Finally, ssVEP power and visual discomfort were positively correlated in most conditions in all groups, including PSE patients, for whom this link is highly relevant. Such a correlation had previously only been shown in HC^30^. Here we extend this finding to a diverse set of stimulus characteristics and confirm it in PSE patients. Since ssVEP power increased prior to PPR onset, visual discomfort could give patients a useful warning signal for preventing seizure by avoiding the stimulus, to use filtered glasses or to cover one eye with the palm of a hand.

Given that stimuli were presented in order of increasing risk, cumulative effects across trials cannot be fully excluded as a contributor to the rise in ssVEP power with stimulus intensity. Such effects, however, would be expected in all groups and therefore cannot explain group differences. Moreover, chromatic responses varied systematically with color pair, suggesting that stimulus properties were the main driver. Likewise, the upward trend in ssVEP power in the field size condition, albeit not significant, was seen only in responsive PSE patients. Finally, the observed increases in ssVEP power, are consistent with the well-established dependence of visual evoked responses on contrast^18–20,57^ and stimulus size^18,55^. Adaptation is also unlikely to have affected our results. Retinal adaptation in the magnocellular pathway may be induced within 20 s and was shown to recover with a time constant of about 6 s^60^, whereas cortical flicker adaptation, which is strongest around 10-20 Hz, has typically been demonstrated after 2-3 minutes of exposure^61,62^. Our 5 s flickering trains separated by 18 s breaks were therefore unlikely to produce cumulative adaptation. Although, uniform field flickers can attenuate responses to subsequent stimuli, particularly achromatic flickers carried by the magnocellular pathway, these effects were shown to last only up to about 10 s^47^. Our break between trials was longer than this (18 s) and is also more than three times the interval Parra et al.^22^ used to avoid habituation^63^. Moreover, visual discomfort does not decline with adaptation^62^, so the discomfort ratings would be unaffected even if some adaptation had occurred. PSE is not a common form of epilepsy, hence the patient count of the study was relatively low. Additionally, to keep the session duration manageable for patients, each stimulus was presented only once. However, the achromatic luminance modulation depth trials were repeated at two sizes in eight and 13 PSE patients, and the field size condition presented at the same frequency at several sizes. Both provided some internal replication, as a PPR evoked at a smaller size would be expected to recur at larger sizes. Patients’ medication may also have reduced ssVEP responses^64,65^. Finally, we tested with eyes open to approximate TV viewing, whereas eyes-closed conditions are known to be the most provocative in IPS procedure^66^.

Our findings support the focus of current guidelines on saturated red, as only red-containing pairs elicited PPRs. However, guidelines should highlight the importance of chromaticity separation and assess chromatic and luminance modulation in combination rather than separately. For achromatic flicker, PPR thresholds for luminance modulation and field size appeared higher than those translated from patterned stimuli, indicating that such limits do not transfer directly to diffuse flicker. Flicker guidelines should therefore be based on tests with flickering, and possibly with revised thresholds for their size and luminance modulation. Establishing such thresholds will require further studies, which should also include children and adolescents, as they are the most affected population. The results of this study could also inform current screening procedures, which rely solely on the highly standardized white flickering light (IPS) at increasing and decreasing frequencies. Our findings show that chromatic characteristics are important modulators of PPR risk. Dynamic and highly variable, colored visual stimuli are frequently encountered in everyday life (through smartphones, video games, virtual reality). A more nuanced understanding of provocative visual stimuli is therefore clinically important, both for PSE screening and for individual risk assessment. Future studies could therefore influence both additional clinical screening procedures and refined guidelines for video and gaming content assessment. Finally, beyond these proposed changes for guidelines, our results also point to individual objective and subjective markers of risk. The increase in ssVEP power before PPR onset could serve as an early warning sign of cortical hyperexcitability and seizure risk. Because ssVEP power correlated with visual discomfort, the latter may give patients an accessible indicator of risk.

## Methods

### Participants

The cohort included 13 photosensitive epilepsy patients (PSE, mean age = 35 ± 12, 11 females), with prior confirmed PSE diagnosis, 12 non-photosensitive patients with epilepsy (PWE, mean age = 33 ± 8, 9 females) and 14 healthy controls (HC, mean age = 28 ± 4, 11 females). The diagnosis of PSE or lack thereof was further confirmed by the intermittent photic stimulation procedure (IPS), which was administered for all participants on the day of testing per the International Federation of Clinical Neurophysiology guidelines^14,67^. PSE was determined by the observation of a photoparoxysmal response (PPR) under IPS by an independent medical professional. Participants in the PWE or HC group showed no PPR activity. Members of the HC group had no history of epilepsy, psychiatric or psychological conditions and had no trauma to the head or any surgery to the brain. None of our participants suffered from substance use disorder and all had normal or corrected to normal vision. Patients in the PWE and PSE group were under antiseizure medication (ASM) detailed in Table 1 along with the type of epilepsy each patient was diagnosed with. All participants provided written consent prior to participation under the Declaration of Helsinki, with approval from the local ethics committee (KEK Zürich, KEK number 2024-00401). The study was conducted in accordance with the Good Clinical Practice guidelines. Patients and their EEG’s were closely monitored by the study coordinator and a medical doctor during visual stimulation. One PSE patient discontinued stimulation after the eight trial of the first condition which was the isoluminant chromaticity separation. For this PSE patient, trials up that point are included. All participants were granted breaks in between stimulation and could stop stimulation at any time. The study took altogether two hours to complete.

**Table 1.** Patient characteristics. Abbreviations: ASM = antiseizure medication; BRV = Briviact; CLB = clobazam; CNB = cenobamate; EEM = eyelid myoclonia; EFX = Efexor; F = female; Fr = frontal; FE = focal epilepsy; GGE= genetic generalized epilepsies; GTCS = generalized tonic clonic seizures; IGE = idiopathic generalized epilepsy; ILAE = International League Against Epilepsy; JME = juvenile myoclonic epilepsy; LCM = lacosamide; LEV = levetiracetam; LTG = lamotrigine; LYR = Lyrica; M = male; OXC = oxcarbamazepine; PWE = Patients with epilepsy; ST= structural; TL = temporal lobe; UC = unclear; URB: Urbanyl; VPA = valproate; ZNS = zonisamide

|  |  | **Electroclinical** | **details** |  |  |
| **Patient ID** | **Age range** | **Sex** | **ILAE syndrome** | **ILAE Subtype** | **ASMs** |
|---|---|---|---|---|---|
| **PSE** |  |  |  |  |  |
| 1 | 30-34 | F | GGE | EEM | OXC |
| 2 | 35-39 | F | UC | GTCS | LTG |
| 3 | 25-29 | F | GGE | GTCS | LTG, VPA, LEV |
| 4 | 25-29 | F | GGE | JME | LEV |
| 5 | 40-44 | F | GGE | IGE | VAP, BRV |
| 6 | 30-34 | M | GGE | EEM | LTG, ZNS |
| 7 | 30-34 | F | GGE | GTCS | LTG |
| 8 | 40-44 | F | GGE | UC | VPA, LYR, EFX |
| 9 | 15-19 | F | GGE | EEM | LEV |
| 10 | 20-24 | F | GGE | JME | LMT |
| 11 | 60-64 | F | FE | UC | LTG |
| 12 | 45-49 | F | GGE | GTCS | LMT |
| 13 | 40-44 | M | GGE | IGE | VPA |
| **PWE** |  |  |  |  |  |
| 1 | 30-34 | F | UC | ST | LTG |
| 2 | 20-24 | F | GGE | JME | LTG |
| 3 | 25-29 | M | GGE | TL | BRV, LTG, |
| 4 | 40-44 | F | GGE | TL | LTG, CLB, OXC |
| 5 | 25-29 | F | ST | GTCS | LTM, BRV, OXC |
| 6 | 25-29 | M | UC | - | LTM |
| 7 | 30-34 | F | GGE | TL | OXC, BRV |
| 8 | 40-44 | F | GGE | TL | LCM, LCM |
| 9 | 20-24 | F | UC | GTCS | LEV |
| 10 | 60-64 | F | UC | GTCS | LTM |
| 11 | 40-44 | F | FE | TL | LEV |
| 12 | 20-24 | M | GGE | IGE | LTG, VPA, |

### Screening questionnaires

As a first step and exclusion criteria, all participants completed the Ishihara test^68^ for red-green deficiency. Upon completion of this assessment participants were tested for mild cognitive impairment with the Montreal Cognitive Assessment (MoCA)^36^, for general sleepiness with the Epworth Sleepiness Scale (ESS)^69^ and for photophobia/visual discomfort with the 12-item Utah Photophobia Symptom Impact Scale (UPSIS-12)^37^. One member of the PWE group refused to complete the MoCA. Patients in the PSE and PWE group additionally completed the 31-item Quality of Life with Epilepsy questionnaire^38^. The screening questionnaires took approximately 20 minutes to complete. Between group differences were assessed with Mann-Whitney U test and p values were corrected with the Benjamini-Hochberg (FDR) method.

### Apparatus & Study procedure

Prior to any visual stimulation we recorded resting state activity for 2 minutes, 1 minute with eyes open during which they were asked to look at the fixation cross in the middle of the screen and 1 minute eyes closed. Afterwards IPS was administered using the Micromed Neurowerk F40 photic stimulator. The IPS procedure is explained in detail in our previous work^7^ and takes approximately 5 minutes to complete.

Visual stimulation was presented on a SONY OLED A95L (model number: XR-65A95L) 65 inch (W: 144 cm, H: 83 cm; Resolution 3840, 2160) TV in standard dynamic range (SDR) and professional mode. Stimuli flickered at 15 Hz and were presented at a display refresh rate of 60 Hz (4 frames per cycle). To control its luminance, our display does not use pulse width modulation (i.e. switching between on and off), but rather its luminance shows only a small dip (every 8 ms) synchronized with the refresh rate^70^. One condition took 273s ∼ 4.6 minutes to complete. Participants were sitting in a comfortable chair in a darkened room, 150 cm away from the device. A Tobii eyetracker recorded the eye movements and fixation points and was positioned 50 cm away from the participant (Figure 1A; Supplementary: Figure 1, Table 5). The first round of participants completed three conditions with 12 trials in each. Each trial started with a fixation cross in the middle of the screen, followed by a flickering disk (5 s) and then a resting period (8 s) where a fixation cross was shown with the goal of getting rid of any motion after affects (MAE). At the end of the trial participants were asked to rate their visual discomfort between 0-10 based on the stimuli they just saw (Figure 1B). A Likert scale is commonly used to measure discomfort^29,30,59^ and was proved to be robust in those with intellectual disabilities^71^ as some participants were mildly cognitively impaired. Visual discomfort was explained to participants as a physical feeling of discomfort elicited by a visual stimuli that can manifest in eye pain, headache, nausea, gastrointestinal pain, the urge to close the eyes or look away from the stimulus. It is not the feeling of finding the stimuli aesthetically unpleasant^27,28^.

In all conditions, the visual stimulation was shaped as a disk presented in the middle of the screen. Participants looked at the stimuli with both eyes open. In between trials, participants were encouraged to look at the fixation cross shown on the screen. The temporal frequency of the flickering disk was set to 15 Hz based on prior studies that showed this frequency as highly triggering^7,14^. In this current study, we also found 15 Hz to be among most triggering frequencies (Supplementary Figure 2B, Table 6). In each of the three conditions, we modulated one visual characteristic at a time while everything else was kept constant. The conditions were counterbalanced between participants to ensure the results are not due to ordering effects. For each condition, the luminance of the stimulus and background was determined based on repeated measurements with a SpectraScan Spectroradiometer (PR-730). The PR-730 provides measurements of various light sources’ photo and colorimetric properties. This ensured that luminance was presented in accordance with the size and color specifications the display can reproduce without loss of brightness over 60 minutes of continuous operation (Supplementary: Figure 3A&B, Table 7&8, 9). All visual stimuli were made and delivered with Psychopy (version 2024.2.3).

In one condition we modulated chromaticity separation between blue-green (B-G), red-green (R-G) and red-blue (R-B) color pairs. Chromaticities were derived from the measured u’v’ coordinates of the display primaries. Following Haigh et al.^29^, color pairs were placed equidistant on either side of the midpoint between two primaries (R-G, R-B, B-G), with separations adapted to the gamut of our display (Figure 1C). Luminance was set to 100 cd/m^2^ for all colors to achieve isoluminance. Chromaticity separation, defined as the Euclidean distance between the two chromaticities of a pair in CIE 1976 u’v’, was set to small (mean 0.03, range 0.02-0.03), medium (mean 0.18, range 0.16-0.21), large (mean 0.32, range 0.30-0.33) and primary (mean 0.36, range 0.32-0.41) (Figure 1C). Because the blue channel could not reach the required luminance, the blue end of the large and primary B-G pairs and of the medium and large R-B pairs was constrained to the most saturated blue achievable at 100 cd/m^2^. For these pairs, increases in separation were realized on the green and red side only. Gamma correction of 2.4 was applied before conversion to RGB values. The background was set to grey and matched the stimuli in luminance. Stimulation began at the small separation level, with each color of the pair flickering against each other for 5 s in the order of B-G, R-G, R-B. The same sequence was then repeated at medium, large and primary separation. Primary separation used the display primaries, except for blue (described above). Disk size was held constant at 16.02° not only exceeding the maximum of 25% of a 10° visual field allowed by the WCAG 2.1 (SC 2.3.1)^11^ but covering the entire 10° of visual field. It was however, still smaller than the 25% of the entire screen area threshold recommended by ITU-BT^10^. In another condition, we modulated luminance modulation depth between achromatic disk pairs flickering against each other, with one disk increasing and the other decreasing in luminance from trial to trial. Luminance was defined by RGB values of the display, starting form 70% of its peak white luminance at the given disk size, which also served as the background luminance (∼185 cd/m^2^). Disks were modulated stepwise, beginning at a 1% deviation above and below the background and continuing through 2, 4, 8, 10, 12, 14, 16, 18, 22, 24, 26 and 30% (100-260 cd/m²; Figure 1D). Disk size was held constant at 16.02°, matching the chromaticity-separation condition.

Lastly, we modulated the field size of a white disk (350 cd/m^2^) flickering against a black background (0 cd/m^2^). Size increased with each trial from 0.9° through 1.95, 3, 4, 5, 7, 10, 13, 16, 20, 25 and 30°, while the luminance of the disk and the background was held constant.

After testing, nine PSE patients, two further conditions were added. The first comprised of achromatic luminance modulation depth condition with the same specifications as above but an increased stimulus size 23.84° (taking up the entire 10° of visual field, 0.135 sr), achieved by reducing the viewing distance to 100 cm. The second new condition introduced luminance modulation at two levels, along with chromaticity separation. The trials that had proved provocative in the isoluminant condition were used, namely the medium and large R-G and R-B pairs. Luminance was set to 120/80 cd/m^2^ and then to 140/60 cd/m^2^ for the medium and large separation pairs i.e. for an R-B pair, for instance, red was set to 120 cd/m^2^ and blue to 80 cd/m^2^. G-R pairs were also included to assess the effect of green being brighter than red. A B-R reversal was not possible, nor was a large R-B pair at 140/60 cd/m^2^, owing to display limitations. At 140/60 cd/m^2^, the red channel reached its maximum in two pairs (Medium R-B and Large R-G), which shifted the chromaticity of the red color towards its partner, reducing the separation of the medium R-B pair to 0.148 (71% of its isoluminant counterpart) and that of the large R-G pair to 0.284 (87%). Mean luminance was 100 cd/m^2^, matching the isoluminant condition, and the background was likewise held at 100 cd/m^2^. This amounted to 11 trials at a constant size of 16.02°.

A subset of PSE patients (n = 5) was retested on a second occasion, completing the resting-state recording and IPS as a measure of baseline activity, followed by the two new conditions. Comparisons of baseline resting-state activity and IPS responses between the first and second sessions are provided in the supplementary material (Supplementary: Figure 4&5; Table 10). No significant differences were found between the two sessions.

Resting-state recording and all visual stimulation was performed under EEG monitoring.

### EEG data acquisition & preprocessing steps

EEG was recorded with 25 sintered Ag/AgCl scalp EEG electrodes under the 10-20 system (Figure 1A), sampled at 4096 Hz. Additional electrodes were used as reference and ground on the left and right cheek of the participants. Electrode impedance was kept between 2 and 5 KΩ. The recordings were captured with the Micromed Ambulatory System (Micromed Evolution Plus, 40 channels) and reviewed with Brain Quick (System Plus Software version 1.02.0002). For further analysis 25-channel EEG recordings were loaded with Python (version 3.12.12)^72^ from .trc formats. The signal was bandpass filtered between 1.0-65.0 Hz and notch filtered at 50 Hz to remove line noise. Independent component analysis was used to remove eye artifacts. Bad channels and frontopolar electrodes (due to frequent muscle/eye artifacts) were removed from further analysis. The average of electrodes served as reference. Finally, the signal was resampled at 256 Hz. If a trial contained large amounts of noise due to movement, it was rejected, for details see Supplementary Table 11.

### ssVEP and PPR

Trials were segmented from the entire recording. Trial segments all had 76 triggers, 12 trials per condition (11 for luminance modulated chromaticity condition). We calculated power at occipital electrodes (O1, O2) in the PPR band i.e. 3-4 Hz, using the multitaper method (Slepian sequences) as implemented in MNE-Python (version: 1.10.2)^73,74^. Spectra were computed over the full duration of each trial segment using a frequency smoothing bandwidth of 1 Hz, yielding ∼4 tapers, with adaptive weighting and full normalization (units: V^2^/Hz). Estimates were obtained between 0 and 65 Hz at a frequency resolution of 0.2 Hz. Multitaper was chosen as a method as it gives a lower-variance, more stable estimate of power spread across a band. This is suitable for a non-phase-locked, response like 3-4 Hz PPR. In the raw recording, trials were separately checked for PPR occurrence by an independent EEG specialist.

Next, we calculated power at O1 and O2 in the ssVEP band (stimulation frequency and harmonics). The Hanning window was applied to each 5 s segment prior to fast Fourier transform. The Hann taper suppresses spectral leakage and limits contamination of the neighbouring-freqeuncy activity hence it was the preferred method in this case. The ssVEP is a phase-locked peak at the frequency specific to the stimulation frequency, which the multitaper averaging would smooth over. ssVEP was calculated at fundamental (14.5-15.5. Hz), first harmonic (29.5-30.5 Hz) and second harmonic (44.5-45.5 Hz), each ± 1 Hz, to have the full response of each participant to the stimuli^42^.

Both PPR and ssVEP have been baseline corrected to their eyes open resting state recording. For this we cut the one minute recording to 5 s segments and used their average as to correct the power values log_10_(task/rest) per trial. For PPR and ssVEP the eyes open baseline power was calculated at the same frequency bands with the respective method. For ssVEP we first baseline corrected each of the harmonics before summing them for final value.

### Wavelet analysis

In the isoluminant chromatic condition, in which five patients experienced a PPR, we examined the period preceding PPR onset across 15 PPR-positive trials (PPR+).

An independent EEG specialist marked each PPR onset on the raw EEG, blind to the time-frequency analysis. Within each patient, these PPR+ trials were compared to trials without PPR (PPR-) of the same color pair at different separation levels. For each trial we took the median power from 0.4 s after stimulation onset to the PPR onset, summed across the fundamental and its first two harmonics (15, 30, and 45 Hz, each ± 1 Hz). For PPR- trials, the onset was set to the median onset of the PPR+ trials of the same patient and color pair. If there was only one PPR+ trial the same onset was taken for PPR-. Occipital electrodes (O1,O2) were averaged and decomposed with complex Morlet wavelets from 2 to 45 Hz in 0.5 Hz steps, using cycles = f/2 capped at 7. Therefore, wavelet duration was constant at 0.5 s below 14 Hz and 7/f above it. In this analysis, power was analyzed raw, without baseline correction since every comparison was made within patient and within condition.

For each comparison (one patient, one color pair) the median of the PPR+ trials were divided by the median of the PPR- trials, giving one value per comparison. We report the median across comparisons and the number above one. To test whether the difference was specific to the driven frequencies, in the same trials and using the same window length pre-PPR, we computed ratios in two lower bands and one higher band (2-4, 4-8, and 20-22 Hz). Since at lower frequencies cycles = f/2 gives a spectral width of 4.71 at all frequencies below 14 Hz, the two lower bands overlap and are not independent of one another. The 20-22 Hz band responds at half power down to 16.6 Hz and so is not fully independent of the fundamental either.

Whether pre-onset ssVEP power was higher in PPR+ than in PPR- trials was assessed with a two-sided stratified permutation test. Within each patient and color pair comparison, the PPR+/PPR- labels were randomly reassigned among that comparison’s trials, keeping the number of trials in each group fixed. The test statistic was the median across comparisons of log_10_ (median PPR+ power / median PPR- power). Log-transformation was used so that increases and decreases of the same factor count equally in the two-sided test. Resamples were set to n = 1000.

### Mixed effects models

Mixed-effects models were fitted to the baseline-corrected ssVEP power (fundamental plus two harmonics) in all conditions, in Python using the MixedLM implementation in statsmodels (version 0.14.5). Random effects per patient were included throughout, so that repeated trials from the same patient were treated as correlated rather than independent. Estimates, standard errors and confidence intervals were based on restricted maximum likelihood (ML) refits, since REML likelihoods are not comparable across models differing in their fixed effects. Optimization used L-BFGS with Powell as a fallback. The two achromatic modulation-depth conditions required Powell. Where stimulus intensity entered the model, it was mean-centered within condition. This resulted in that the isoluminant chromaticity condition’s axis has an ordinal rank (medium = 1, large = 2, primary = 3) rather than physical quantity, hence slopes are not comparable across condition.

PSE patients were grouped into responsive (a PPR elicited in at least one trial) and non-responsive (no PPR in any trial) patient group. Models were evaluated with a likelihood-ratio (LR) omnibus test, followed by pairwise comparisons against the responsive group only. Within-group differences were tested with Wald tests (asymptotic normal approximation, statsmodel) while between group differences with non-parametric permutation tests (1000 resamples), using the difference between groups divided by its standard error test statistic. All reported p values from both tests are FDR-corrected. In the isoluminant chromaticity condition were FDR-corrected separately from between group tests. The first model took ssVEP power (log_10_ ratio) as the outcome, group as fixed effect and a per-patient random intercept (Figure 4A). Collapsing the stimulus axis, it tested whether groups differ in overall ssVEP power.

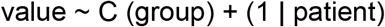

The second model examined the relationship between ssVEP power and stimulus intensity and how it differs between groups. The fixed effects were defined as group, stimulus intensity and their interaction. Random effects were a per-patient intercept and an uncorrelated per-patient slope for stimulus intensity, the intercept-slope covariance being fixed at zero rather than estimated. All four conditions retained this full structure (Figure 4B). Marginal slopes were additionally tested to establish whether each group’s average within participant change in ssVEP power with stimulus intensity differed from zero (Figure 4C).

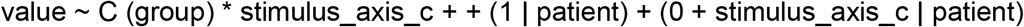

Two models were fitted for the luminance modulated chromaticity separation condition. Because of the smaller number of patients in this condition, only a random intercept was estimated per patient, and responsive and non-responsive PSE patients were analyzed together. The first model tested the interaction between chromaticity separation and luminance modulation, with color pair included as a covariate. Significant interactions were followed up by testing luminance main effect within each color pair, with FDR correction within each group.

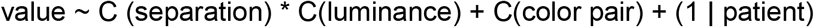

The second model tested the interaction between color pair and luminance modulation, with chromaticity separation included as covariate (Figure 5).

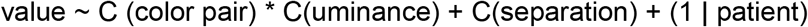

### Comparison of R-G and G-R luminance modulated chromaticity

To test whether ssVEP power depends on which member of the R-G pair carries the higher luminance, R-G and G-R trials were compared directly. The two shared the same chromaticities and the same nominal luminance assignment and differed only in which disk was the brighter member. Hence, each R-G trial had an exactly matched G-R counterpart at the same chromaticity separation (medium, large) and modulation depth (120-80, 140-60 cd/m²). This gave four matched cells per patient. For each patient and cell, we took the difference in baseline-corrected ssVEP power (green brighter minus red brighter) and tested these differences against zero with a one-sample Wilcoxon signed-rank test, separately for each cell and group. p values were corrected with FDR.

### Visual discomfort

Visual discomfort (0-10) ratings were collected from each participant in response to each trial. The group median with interquartile ranges (IQR) is reported (Figure 6). We performed subject level correlation between ssVEP power and discomfort ratings in each condition reporting the individual and the group median correlation coefficients (r) as well as population level correlations.

## Data availability

Data and code for analysis will be made available upon reasonable request.

## Acknowledgments

We thank Dr. med Adham Elshahabi, Dr. med Annalisa Leiser, Dr. med Elisabeth Boudriot for supporting data collection. We also thank all participants for taking part in this study. During the preparation of this work, the authors used Claude in order to improve text clarity and to assist code-related tasks.

## Author contributions

L.T., A.W., T.D., and L.I. conceived and designed the research. R.R., J.B., and L.I. provided clinical classification and verification of the underlying data. L.T., T.D. analyzed the data. LT., T.D., and L.I. interpreted the results. L.T. prepared the figures. L.T. drafted the manuscript. L.T., A.W., T.D., and L.I. edited and revised the manuscript. All authors read and approved the final version of the manuscript.

## References

1. Fisher, R. S. et al. Visually sensitive seizures: An updated review by the Epilepsy Foundation. Epilepsia 63, 739–768 (2022).

2. Martins Da Silva, A. & Leal, B. Photosensitivity and epilepsy: Current concepts and perspectives—A narrative review. Seizure 50, 209–218 (2017).

3. Fisher, R. S., Harding, G., Erba, G., Barkley, G. L. & Wilkins, A. Photic- and Pattern-induced Seizures: A Review for the Epilepsy Foundation of America Working Group. Epilepsia 46, 1426–1441 (2005).

4. Wilkins, A. J., Bonanni, P., Porciatti, V. & Guerrini, R. Physiology of Human Photosensitivity. Epilepsia 45, 7–13 (2004).

5. Moeller, F. et al. Mapping brain activity on the verge of a photically induced generalized tonic–clonic seizure. Epilepsia 50, 1632–1637 (2009).

6. Siniatchkin, M. et al. Spreading photoparoxysmal EEG response is associated with an abnormal cortical excitability pattern. Brain 130, 78–87 (2006).

7. Timar, L. et al. Functional network dynamics in photosensitive epilepsy depend on stimulation frequency and photoparoxysmal ELECTROENCEPHALOGRAPHIC response. Epilepsia 66, 3907–3919 (2025).

8. Varotto, G. et al. Enhanced frontocentral EEG connectivity in photosensitive generalized epilepsies: A partial directed coherence study. Epilepsia 53, 359–367 (2012).

9. Benedetto, A. et al. Altered cortical synchronization in photosensitive idiopathic generalized epilepsy. Epilepsia epi.70425 (2026) doi:10.1002/epi.70425.

10. ITU-R. (2023). Recommendation ITU-R BT.1702-3 (11/2023) - Guidance for the reduction of photosensitive epileptic seizures caused by television.

11. WCAG 2.2. Web Content Accessibility Guidelines 2.2. https://www.w3.org/TR/WCAG22/ (2024).

12. Harding Flash and Pattern Analyser (HardingFPA). Cambridge Research Systems Ltd.

13. Harding, G., Wilkins, A. J., Erba, G., Barkley, G. L. & Fisher, R. S. Photic- and Pattern-induced Seizures: Expert Consensus of the Epilepsy Foundation of America Working Group. Epilepsia 46, 1423–1425 (2005).

14. Kasteleijn-Nolst Trenité, D., et al. Methodology of photic stimulation revisited: Updated European algorithm for visual stimulation in the EEG laboratory. Epilepsia 53, 16–24 (2012).

15. Wilkins, A., Emmett, J. & Harding, G. Characterizing the Patterned Images That Precipitate Seizures and Optimizing Guidelines To Prevent Them. Epilepsia 46, 1212–1218 (2005).

16. Wilkins, J. A. Visual Stress. (Oxford University Press, 1995).

17. Leijten, F. S. S., Dekker, E., Spekreijse, H., Kasteleijn-Nolst Trenité, D. G. A. & Van Emde Boas, W. Light diffusion in photosensitive epilepsy. Electroencephalography and Clinical Neurophysiology 106, 387–391 (1998).

18. Wilkins, A. J. et al. Television epilepsy — The role of pattern. Electroencephalography and Clinical Neurophysiology 47, 163–171 (1979).

19. Wilkins, A. J., Binnie, C. D. & Darby, C. E. VISUALLY-INDUCED SEIZURES. 15, 85– 117 (1980).

20. Harding, G. F. A. & Fylan, F. Two Visual Mechanisms of Photosensitivity. Epilepsia 40, 1446–1451 (1999).

21. Binnie, C. D. et al. Characterizing the Flashing Television Images that Precipitate Seizures. J SMPTE 111, 323–329 (2002).

22. Parra, J., Lopes Da Silva, F. H., Stroink, H. & Kalitzin, S. Is colour modulation an independent factor in human visual photosensitivity? Brain 130, 1679–1689 (2007).

23. Takahashi, Y., Fujiwara, T., Yagi, K. & Seino, M. Wavelength Dependence of Photoparoxysmal Responses in Photosensitive Patients with Epilepsy. Epilepsia 40, 23–27 (1999).

24. Shirakawa, S., Funatsuka, M., Osawa, M., Fujita, M. & Oguni, H. A Study of the Effect of Color Photostimulation from a Cathode-ray Tube (CRT) Display on Photosensitive Patients: The Effect of Alternating Red–Cyan Flicker Stimulation. Epilepsia 42, 922–929 (2001).

25. Haigh, S. M., Cooper, N. R. & Wilkins, A. J. Chromaticity separation and the alpha response. Neuropsychologia 108, 1–5 (2018).

26. Harding, G. R. A. TV can be bad for your health. Nat Med 4, 265–267 (1998).

27. Penacchio, O., Otazu, X., Wilkins, A. J. & Haigh, S. M. A mechanistic account of visual discomfort. Front. Neurosci. 17, 1200661 (2023).

28. Vinkers, C. D. W., Kaspiris-Rousellis, C., Halow, S., Maus, G. W. & Vlaskamp, B. N. S. A visual discomfort questionnaire for use in research and applied settings. Displays 83, 102737 (2024).

29. Haigh, S. M. et al. Discomfort and the cortical haemodynamic response to coloured gratings. Vision Research 89, 47–53 (2013).

30. Patterson Gentile, C. & Aguirre, G. K. A neural correlate of visual discomfort from flicker. Journal of Vision 20, 11 (2020).

31. Wilkins, A. et al. A NEUROLOGICAL BASIS FOR VISUAL DISCOMFORT. Brain 107, 989–1017 (1984).

32. Meidan, R. & Bonneh, Y. S. Pattern-induced visual discomfort and its cumulative effects revealed by pupillary measures. Front. Hum. Neurosci. 19, 1723675 (2026).

33. Lindquist, L. C., McIntire, G. R. & Haigh, S. M. The effects of visual discomfort and chromaticity separation on neural processing during a visual task. Vision Research 182, 27–35 (2021).

34 . Kasteleijn-Nolst Trenité, D. G. A. Photosensitivity in Epilepsy: Electrophysiological and Clinical Correlates. (Munksgaard, Copenhagen, 1989).

35. Jordan, J. B. & Vanderheiden, G. C. International Guidelines for Photosensitive Epilepsy: Gap Analysis and Recommendations. ACM Trans. Access. Comput. 17, 1–35 (2024).

36. Nasreddine, Z. S. et al. The Montreal Cognitive Assessment, MoCA: A Brief Screening Tool For Mild Cognitive Impairment. J American Geriatrics Society 53, 695–699 (2005).

37. Cortez, M. M. et al. Validation of a photophobia symptom impact scale. Cephalalgia 39, 1445–1454 (2019).

38. Cramer, J. A. et al. Development and Cross-Cultural Translations of a 31-Item Quality of Life in Epilepsy Inventory. Epilepsia 39, 81–88 (1998).

39. O’Hare, L., Hibbard, P. B. & Wilkins, A. J. Evidence for increased background neural noise in migraine with aura: Hyperactive but not hyperresponsive. Headache 66, 615–632 (2026).

40. Strigaro, G., Prandi, P., Varrasi, C., Monaco, F. & Cantello, R. Defective visual inhibition in photosensitive idiopathic generalized epilepsy. Epilepsia 53, 695–704 (2012).

41. Parra, J. et al. Gamma-band phase clustering and photosensitivity: is there an underlying mechanism common to photosensitive epilepsy and visual perception? Brain 126, 1164–1172 (2003).

42. Retter, T. L., Rossion, B. & Schiltz, C. Harmonic Amplitude Summation for Frequency-tagging Analysis. Journal of Cognitive Neuroscience 1–22 (2021) doi:10.1162/jocn_a_01763.

43. Tsoneva, T., Garcia-Molina, G. & Desain, P. SSVEP phase synchronies and propagation during repetitive visual stimulation at high frequencies. Sci Rep 11, 4975 (2021).

44. Wilkins, A. J., Darby, C. E. & Binnie, C. D. NEUROPHYSIOLOGICAL ASPECTS OF PATTERN-SENSITIVE EPILEPSY. Brain 102, 1–25 (1979).

45. Derrington, A. M. & Lennie, P. Spatial and temporal contrast sensitivities of neurones in lateral geniculate nucleus of macaque. The Journal of Physiology 357, 219–240 (1984).

46. Krauskopf, J., Williams, D. R. & Heeley, D. W. Cardinal directions of color space. Vision Research 22, 1123–1131 (1982).

47. Patterson Gentile, C., Spitschan, M., Taskin, H. O., Bock, A. S. & Aguirre, G. K. Temporal Sensitivity for Achromatic and Chromatic Flicker across the Visual Cortex. J. Neurosci. 44, e1395232024 (2024).

48. Liu, J. & Wandell, B. A. Specializations for Chromatic and Temporal Signals in Human Visual Cortex. J. Neurosci. 25, 3459–3468 (2005).

49. Engel, S., Zhang, X. & Wandell, B. Colour tuning in human visual cortex measured with functional magnetic resonance imaging. Nature 388, 68–71 (1997).

50. Porciatti, V., Bonanni, P., Fiorentini, A. & Guerrini, R. Lack of cortical contrast gain control in human photosensitive epilepsy. Nat Neurosci 3, 259–263 (2000).

51. Stauch, B. J., Peter, A., Ehrlich, I., Nolte, Z. & Fries, P. Human visual gamma for color stimuli. eLife 11, e75897 (2022).

52. Kaneko, S., Kuriki, I. & Andersen, S. K. Steady-State Visual Evoked Potentials Elicited from Early Visual Cortex Reflect Both Perceptual Color Space and Cone-Opponent Mechanisms. Cerebral Cortex Communications 1, tgaa059 (2020).

53. Martinovic, J. & Andersen, S. K. Cortical summation and attentional modulation of combined chromatic and luminance signals. NeuroImage 176, 390–403 (2018).

54. Parra, J. et al. Removal of epileptogenic sequences from video material: The role of color. Neurology 64, 787–791 (2005).

55. Duszyk, A. et al. Towards an Optimization of Stimulus Parameters for Brain-Computer Interfaces Based on Steady State Visual Evoked Potentials. PLoS ONE 9, e112099 (2014).

56. Harding, G. F. A. & Jeavons, P. M. Photosensitive Epilepsy. (Mac Keith Press, London, 1994).

57. Hermes, D., Kasteleijn-Nolst Trenité, D. G. A. & Winawer, J. Gamma oscillations and photosensitive epilepsy. Current Biology 27, R336–R338 (2017).

58. Vranic-Peters, M. et al. Response to photic stimulation as a measure of cortical excitability in epilepsy patients. Front. Neurosci. 17, 1308013 (2024).

59. Yoshimoto, S., Iizuka, H. & Takeuchi, T. Visual discomfort and chromatic flickers. Vision Research 226, 108520 (2025).

60. Solomon, S. G., Peirce, J. W., Dhruv, N. T. & Lennie, P. Profound Contrast Adaptation Early in the Visual Pathway. Neuron, Vol. 42, 155–162.

61. Shady, S., MacLeod, D. I. A. & Fisher, H. S. Adaptation from invisible flicker. Proc. Natl. Acad. Sci. U.S.A. 101, 5170–5173 (2004).

62. Yoshimoto, S., Jiang, F., Takeuchi, T., Wilkins, A. J. & Webster, M. A. Adaptation and visual discomfort from flicker. Vision Research 160, 99–107 (2019).

63. Topalkara, K., Alarcón, G. & Binnie, C. D. Effects of flash frequency and repetition of intermittent photic stimulation on photoparoxysmal responses. Seizure 7, 249–255 (1998).

64. Kanazawa, O. & Nagafuji, H. Valproate lowered the amplitude of visual and somatosensory evoked potentials in two cases of untreated juvenile myoclonic epilepsy. Psychiatry Clin Neurosci 51, 425–429 (1997).

65. Geller, A. M., Hudnell, H. Ken., Vaughn, B. V., Messenheimer, J. A. & Boyes, W. K. Epilepsy and Medication Effects on the Pattern Visual Evoked Potential*. Doc Ophthalmol 110, 121–131 (2005).

66. Rubboli, G., Parra, J., Seri, S., Takahashi, T. & Thomas, P. EEG Diagnostic Procedures and Special Investigations in the Assessment of Photosensitivity. Epilepsia 45, 35–39 (2004).

67. Peltola, M., et al. Joint ILAE and IFCN minimum standards for recording routine and sleep EEG. (2022).

68. Birch, J. Worldwide prevalence of red-green color deficiency. J. Opt. Soc. Am. A 29, 313 (2012).

69. Lapin, B. R., Bena, J. F., Walia, H. K. & Moul, D. E. The Epworth Sleepiness Scale: Validation of One-Dimensional Factor Structure in a Large Clinical Sample. J Clin Sleep Med 14, 1293–1301 (2018).

70. Breton, S., Trudeau, B. & Peroramas, J. Sony A95L OLED TV Review. RTINGS.com https://www.rtings.com/tv/reviews/sony/a95l-oled (2025).

71. Hartley, S. L. & MacLean, W. E. A review of the reliability and validity of Likert-type scales for people with intellectual disability. J intellect Disabil Res 50, 813–827 (2006).

72. Python Software Foundation. Python language reference, version 3.12. n.d. Available from: http://www.python.org.

73. Gramfort, A. MEG and EEG data analysis with MNE-Python. Front. Neurosci. 7, (2013).

74. Larson, E. et al. MNE-Python. Zenodo 10.5281/ZENODO.17345411 (2025).

