## Supplementary material for "Flicker-induced cortical excitability and visual discomfort in photosensitive epilepsy: a prospective EEG study"


#### 1. Screening questionnaires Mann Whitney & descriptive statistics

**Table S1. Mann Whitney & descriptive statistics**

| *Mann-Whitney U test* | | | | | |
|---|---|---|---|---|---|
| *Measure* | *Comparison* | *U* | *p_raw* | *p_adj* | *r_rb* |
| UPSIS-12 | PWE vs PSE | 78.0 | 1.000 | 1.000 | 0.0 |
| UPSIS-12 | PWE vs HC | 111.5 | .164 | .323 | 0.33 |
| UPSIS-12 | PSE vs HC | 117.0 | .215 | .323 | 0.29 |
| QOLIE-31 | PWE vs PSE | 37.0 | .028 | .028 | -0.53 |
| MoCA | PWE vs PSE | 73.0 | .953 | .953 | 0.02 |
| MoCA | PWE vs HC | 35.0 | .020 | .060 | -0.55 |
| MoCA | PSE vs HC | 49.5 | .043 | .064 | -0.46 |

| *Descriptives* | | | | | |
|---|---|---|---|---|---|
| *Measure* | *n* | *Median* | *IQR* | *Min* | *Max* |
| **PWE** | | | | | |
| UPSIS-12 | 12 | 17.0 | [12.25,21.00] | 5.0 | 33.0 |
| QOLIE-31 | 12 | 56.54 | [37.79,65.17] | 22.17 | 76.38 |
| MoCA | 11 | 26.0 | [25.00,28.00] | 23.0 | 30.0 |
| **PSE** | | | | | |
| UPSIS-12 | 13 | 17.0 | [11.00,20.00] | 0.0 | 38.0 |
| QOLIE-31 | 13 | 79.4 | [57.03,83.56] | 45.2 | 97.08 |
| MoCA | 13 | 26.0 | [24.00,28.00] | 19.0 | 30.0 |
| **HC** | | | | | |
| UPSIS-12 | 14 | 12.0 | [10.00,15.50] | 2.0 | 30.0 |
| MoCA | 14 | 29.0 | [28.00,29.00] | 26.0 | 30.0 |

**Table S1. (Top)** Screening tool scores were compared between groups. Raw and corrected for multiple comparisons values are reported. **(Bottom)** Group descriptive values, group medians with first and third quartiles. PSE = Photosensitive epilepsy patients, HC = Healthy controls, PWE = non-PSE epilepsy patients.

#### 2. Mixed-effects model statistical results

**Table S2. Pairwise contrasts between estimated group means in ssVEP power**

| *Condition* | *Comparison* | *Contrast* | *Delta* | *SE* | *z* | *p* | *p FDR(q)* |
|---|---|---|---|---|---|---|---|
| Chroma | Between | Res. R-G - HC R-G | 0.6691 | 0.7363 | 0.9087 | 0.3736 | 0.4484 |
| Chroma | Between | Res. R-G - Non-Res. PSE R-G | 2.3073 | 0.8387 | 2.7510 | 0.0100 | 0.0300 |
| Chroma | Between | Res. R-G - PWE R-G | 1.8761 | 0.7545 | 2.4865 | 0.0260 | 0.0519 |
| Chroma | Between | Res. R-B - Non-Res. PSE R-B | 2.1177 | 0.8412 | 2.5176 | 0.0080 | 0.0300 |
| Chroma | Between | Res. R-B - PWE R-B | 1.0721 | 0.7583 | 1.4138 | 0.2128 | 0.3192 |
| Chroma | Between | Res. R-B - HC R-B | 0.0868 | 0.7388 | 0.1175 | 0.9151 | 0.9151 |
| Chroma | Within | Res. R-G - Res. R-B | 0.8800 | 0.2759 | 3.1897 | 0.0014 | 0.0057 |
| Chroma | Within | HC R-G - HC R-B | 0.2977 | 0.1733 | 1.7177 | 0.0859 | 0.1145 |
| Chroma | Within | Non-Res. PSE R-G - Non-Res. PSE R-B | 0.6903 | 0.2434 | 2.8366 | 0.0046 | 0.0091 |
| Chroma | Within | PWE R-G - PWE R-B | 0.0760 | 0.1920 | 0.3958 | 0.6923 | 0.6923 |
| FS | Between | Res. - HC | 1.1814 | 0.7253 | 1.6288 | 0.1628 | 0.1628 |
| FS | Between | Res. - Non-Res. PSE | 2.2113 | 0.8154 | 2.7118 | 0.0100 | 0.0300 |
| FS | Between | Res. - PWE | 1.5414 | 0.7411 | 2.0798 | 0.1039 | 0.1558 |

**Table S2.** Omnibus group effect (likelihood ratio test). Isoluminant chromaticity separation (Chroma): $LR = 31.59$, $df = 7$, $p = 4.831e-05$; Field size (FS): $LR = 7.85$, $df = 3$, $p = 0.0492$; Achromatic luminance modulation depth (MD): $LR = 6.69$, $df = 3$, $p = 0.0823$; Achromatic luminance modulation depth closer (MD_closer): $LR = 4.75$, $df = 3$, $p = 0.191$. Delta = difference in mean $\log_{10}$(task/baseline) ratio. Between group contrasts were tested by patient level restricted permutation (1000 permutations). Within patient contrasts are estimated from the variation inside each patient and retain the model based Wald. Res. = Responders, Non-Res. = Non-responders, HC = Healthy controls, PWE = non-PSE epilepsy patients, R-G = Red-Green, R-B = Red-Blue.

**Table S3. Pairwise contrasts between stimulus response slopes**

| *Condition* | *Comparison* | *Contrast* | *Delta* | *SE* | *z* | *p* | *p FDR(q)* |
|---|---|---|---|---|---|---|---|
| Chroma | Between | Res. R-G - Non-Res. PSE R-G | 0.7389 | 0.3101 | 2.3828 | 0.0060 | 0.0180 |
| Chroma | Between | Res. R-G - PWE R-G | 0.5302 | 0.2833 | 1.8718 | 0.0330 | 0.0480 |
| Chroma | Between | Res. R-G - HC R-G | 0.5409 | 0.2745 | 1.9705 | 0.0400 | 0.0480 |
| Chroma | Between | Res. R-B - Non-Res. PSE R-B | 0.7814 | 0.3104 | 2.5170 | 0.0500 | 0.0500 |
| Chroma | Between | Res. R-B - PWE R-B | 0.7550 | 0.2858 | 2.6418 | 0.0400 | 0.0480 |
| Chroma | Between | Res. R-B - HC R-B | 0.8819 | 0.2749 | 3.2084 | 0.0050 | 0.0180 |
| Chroma | Within | Res. R-G - Res. R-B | -0.2881 | 0.2898 | -0.9943 | 0.3201 | 0.6752 |
| Chroma | Within | Non-Res. PSE R-G - Non-Res. PSE R-B | -0.2456 | 0.2561 | -0.9590 | 0.3376 | 0.6752 |
| Chroma | Within | PWE R-G - PWE R-B | -0.0633 | 0.2030 | -0.3120 | 0.7550 | 0.7701 |
| Chroma | Within | HC R-G - HC R-B | 0.0529 | 0.1811 | 0.2923 | 0.7701 | 0.7701 |
| FS | Between | Res. - Non-Res. PSE | 0.0444 | 0.0177 | 2.5066 | 0.0180 | 0.0539 |
| FS | Between | Res. - PWE | 0.0372 | 0.0158 | 2.3496 | 0.0360 | 0.0539 |
| FS | Between | Res. - HC | 0.0051 | 0.0155 | 0.3292 | 0.7542 | 0.7542 |
| MD | Between | Res. - Non-Res. PSE | 0.0725 | 0.0267 | 2.7168 | 0.0380 | 0.1139 |
| MD | Between | Res. - PWE | 0.0455 | 0.0246 | 1.8495 | 0.1069 | 0.1603 |
| MD | Between | Res. - HC | 0.0137 | 0.0238 | 0.5771 | 0.6104 | 0.6104 |
| MD closer | Between | Res. - Non-Res. PSE | 0.0993 | 0.0391 | 2.5376 | 0.0829 | 0.2488 |
| MD closer | Between | Res. - PWE | 0.0525 | 0.0356 | 1.4755 | 0.2947 | 0.3107 |
| MD closer | Between | Res. - HC | 0.0459 | 0.0370 | 1.2395 | 0.3107 | 0.3107 |

**Table S3.** Omnibus group x stimulus intensity interaction (likelihood ratio test): Chroma: $LR = 14.41$, $df = 7$, $p = 0.0444$; FS: $LR = 13.28$, $df = 3$, $p = 0.004$; MD: $LR = 3.15$, $df = 3$, $p = 0.369$; MD_closer: $LR = 6.82$, $df = 3$, $p = 0.078$. Delta = difference in slope per unit of stimulus axis. Between group contrasts were tested by patient level restricted permutation test (1000 permutations). Within patient contrasts are estimated from the variation inside each patient and retain the model based Wald. Res. = Responders, Non-Res. = Non-responders, HC = Healthy controls, PWE = non-PSE epilepsy patients, R-G = Red-Green, R-B = Red-Blue.

**Table S4. Marginal stimulus response slopes tested against zero**

| *Condition* | *Group* | *n* | *b* | *SE* | *LL* | *UL* | *Unit* | *Total* | *z* | *p* | *p FDR(q)* |
| --- | --- | --- | --- | --- | --- | --- | --- | --- | --- | --- | --- |
| Chroma | Res. R-G | 6 | 0.783 | 0.233 | 0.325 | 1.241 | per rank | 1.566 | 3.354 | 7.98e-04 | 0.003 |
| Chroma | Res. R-B | 6 | 1.071 | 0.234 | 0.613 | 1.530 | per rank | 2.142 | 4.578 | 4.69e-06 | 3.75e-05 |
| Chroma | Non-Res. PSE R-G | 7 | 0.044 | 0.204 | -0.356 | 0.444 | per rank | 0.088 | 0.216 | 0.829 | 0.829 |
| Chroma | Non-Res. PSE R-B | 7 | 0.290 | 0.204 | -0.110 | 0.690 | per rank | 0.580 | 1.420 | 0.156 | 0.207 |
| Chroma | PWE R-G | 12 | 0.253 | 0.160 | -0.061 | 0.567 | per rank | 0.506 | 1.577 | 0.115 | 0.184 |
| Chroma | PWE R-B | 12 | 0.316 | 0.164 | -0.005 | 0.638 | per rank | 0.632 | 1.927 | 0.054 | 0.144 |
| Chroma | HC R-G | 14 | 0.242 | 0.144 | -0.041 | 0.525 | per rank | 0.484 | 1.678 | 0.093 | 0.184 |
| Chroma | HC R-B | 14 | 0.189 | 0.144 | -0.094 | 0.472 | per rank | 0.378 | 1.312 | 0.190 | 0.217 |
| FS | Res. | 5 | 0.059 | 0.013 | 0.033 | 0.085 | per deg | 1.717 | 4.439 | 9.04e-06 | 1.81e-05 |
| FS | Non-Res. PSE | 7 | 0.015 | 0.012 | -0.008 | 0.038 | per deg | 0.425 | 1.249 | 0.212 | 0.212 |
| FS | PWE | 12 | 0.022 | 0.009 | 0.005 | 0.039 | per deg | 0.635 | 2.543 | 0.011 | 0.015 |
| FS | HC | 14 | 0.054 | 0.008 | 0.038 | 0.069 | per deg | 1.569 | 6.828 | 8.59e-12 | 3.44e-11 |
| MD | Res. | 5 | 0.120 | 0.020 | 0.080 | 0.160 | per % | 3.482 | 5.888 | 3.91e-09 | 7.81e-09 |
| MD | Non-Res. PSE | 7 | 0.048 | 0.017 | 0.014 | 0.081 | per % | 1.378 | 2.758 | 0.006 | 0.006 |
| MD | PWE | 11 | 0.075 | 0.014 | 0.048 | 0.102 | per % | 2.162 | 5.414 | 6.17e-08 | 8.22e-08 |
| MD | HC | 14 | 0.106 | 0.012 | 0.082 | 0.130 | per % | 3.084 | 8.730 | 2.54e-18 | 1.02e-17 |
| MD closer | Res. | 4 | 0.141 | 0.028 | 0.087 | 0.195 | per % | 4.097 | 5.121 | 3.04e-07 | 1.22e-06 |
| MD closer | Non-Res. PSE | 4 | 0.042 | 0.028 | -0.012 | 0.096 | per % | 1.217 | 1.511 | 0.131 | 0.131 |
| MD closer | PWE | 6 | 0.089 | 0.022 | 0.045 | 0.133 | per % | 2.574 | 3.949 | 7.86e-05 | 1.45e-04 |
| MD closer | HC | 5 | 0.095 | 0.025 | 0.047 | 0.144 | per % | 2.767 | 3.871 | 1.08e-04 | 1.45e-04 |

**Table S4.** b = slope per unit of the stimulus axis, from Table 3. Each slope is tested against zero using the model based Wald test, since these are estimated from variation within patients. Chroma FDR p values are corrected across 8 cells and the remaining conditions across 4 cells. Res. = Responders, Non-Res. = Non-responders, HC = Healthy controls, PWE = non-PSE epilepsy patients, R-G = Red-Green, R-B = Red-Blue.

#### 3. Mixed models: Sensitivity and Linearity check for the luminance modulated chromaticity separation condition

Due to restrictions in the screen's abilities, two pairs (medium R-B and large R-G) did not reach their intended chromaticity at the luminance modulation of 140-60 $cd/m^2$, i.e. they had slightly lower separation than the same level at isoluminant or at 120-80 $cd/m^2$. Hence, both models were repeated as a sensitivity analysis with the measured chromaticity separation ($\Delta u'v'$) of each stimulus entered as a continuous predictor instead of the categorical factor (medium, large).

$$\text{value} \sim \Delta u'v' * C(\text{luminance}) + C(\text{color pair}) + (1 \mid \text{patient})$$

$$\text{value} \sim C(\text{color pair}) * C(\text{luminance}) + \Delta u'v' + (1 \mid \text{patient})$$

All conclusions were unchanged. Chromaticity separation and luminance modulation again showed no interaction in any group (all $> 0.20$), while their color pair x luminance interaction remained significant in PSE patients ($LR = 8.88$, $p = 0.012$) and HC ($LR = 6.98$, $p = 0.031$) but not in PWE ($LR = 1.96$, $p = 0.374$). In PSE patients luminance modulation again increased ssVEP power for R-B ($LR = 9.84$, $p = 0.015$) but not for R-G pairs ($LR = 1.40$, $p = 0.498$).

#### 4. Eyetracking

We used the Tobii Pro Fusion 60 Hz SDK model with the corresponding calibration software (Tobii Pro Eyetracker Manager 2.7.2). The eyetracker stood on a tripod 50 cm away from the participant on a table. Prior to each condition a short eyetracking validation was ran to make sure the participants' head position is correct and the eyes are being tracked properly. This validation procedure was made and delivered with Psychopy (version 2024.2.3). There were five individuals with missing eye tracker recordings (four PSE patients and one HC) due to technical difficulties. A blink was defined as 100-400 ms of signal loss in both eyes[1]. Losses longer than 400 ms were classified as long signal loss. Binocular gaze was averaged per trial, and the trial means were averaged per participant and condition. Gaze variability was quantified as trial-to-trial dispersion (i.e. mean distance of trial averages from the participant's mean position) and within-trial variability (i.e. median across trials of the sample, with standard deviation around the trial mean). Groups were compared per condition with Kruskal-Wallis tests (FDR-corrected), with Mann-Whitney U tests as planned follow-ups.

Data quality was high, with a median of 94-99% valid samples across groups and conditions. In each participant and condition, the mean gaze position was computed per eye for each trial and then averaged across trials. All groups fixated near the screen center, where the stimuli were presented (Suppl. Figure 1A top left, individual participants in Suppl. Figure 1D). Trial-to-trial dispersion was similar across groups. Within-trial gaze variability was descriptively higher in both patient groups (median 0.09-0.11) than in HC (0.03-0.07), with medium to large effect sizes for PSE vs HC ($r = 0.44 – 0.60$). PSE and PWE did not differ from each other, and no group comparison reached significance (smallest $p = 0.051$) (Suppl. Figure 1A right). Blink rates were also highest in PWE across conditions, but did not differ significantly between groups (Suppl. Figure 1B). Finally, longer signal losses were observed mostly in the field size condition, and this was most prominent in HC as shown in Suppl. Figure 1C. This single loss in the HC group seemed to characterize the start of the stimulation period and then dissipated over time. For further statistical values, see Suppl. Table 5.

**Table S5. Eye tracking, eye gaze variability and blinks**

| *Condition (n HC/PWE/PSE)* | *HC* | *PWE* | *PSE* | *p* | *q (FDR)* |
|---|---|---|---|---|---|
| **Valid samples (proportion)** | | | | | |
| Chroma (n = 13/12/9) | 0.98 [0.95-0.99] | 0.98 [0.96-0.99] | 0.98 [0.95-0.99] | - | - |
| Chroma_MD (n = 4/5/6) | 1.00 [0.99-1.00] | 0.96 [0.96-0.98] | 0.97 [0.94-0.98] | - | - |
| MD (n = 12/11/9) | 0.98 [0.96-1.00] | 0.97 [0.95-0.99] | 0.98 [0.97-0.99] | - | - |
| FS (n = 13/12/9) | 0.94 [0.88-0.99] | 0.95 [0.88-0.98] | 0.95 [0.90-0.97] | - | - |
| **Blink rate (blinks/min)** | | | | | |
| Chroma (n = 13/12/9) | 5.0 [1.0-9.0] | 8.0 [1.0-11.3] | 5.0 [3.0-17.0] | 0.730 | 0.862 |
| Chroma_MD (n = 4/5/6) | 1.1 [0.8-5.2] | 13.1 [1.1-15.3] | 10.4 [2.2-24.3] | 0.381 | 0.762 |
| MD (n = 12/11/9) | 4.5 [1.8-13.0] | 8.0 [1.0-17.0] | 5.0 [2.0-10.0] | 0.862 | 0.862 |
| FS (n = 13/12/9) | 7.0 [1.0-11.0] | 12.5 [5.0-21.2] | 10.0 [9.0-10.0] | 0.325 | 0.762 |
| **Long signal loss (proportion of trial)** | | | | | |
| Chroma (n = 13/12/9) | 0.000 [0.000-0.000] | 0.000 [0.000-0.003] | 0.000 [0.000-0.015] | 0.549 | 0.816 |
| Chroma_MD (n = 4/5/6) | 0.000 [0.000-0.000] | 0.000 [0.000-0.000] | 0.000 [0.000-0.000] | 0.677 | 0.816 |
| MD (n = 12/11/9) | 0.000 [0.000-0.000] | 0.000 [0.000-0.000] | 0.000 [0.000-0.000] | 0.395 | 0.816 |
| FS (n = 13/12/9) | 0.000 [0.000-0.088] | 0.000 [0.000-0.032] | 0.000 [0.000-0.024] | 0.816 | 0.816 |
| **Gaze distance from center** | | | | | |
| Chroma (n = 13/12/9) | 0.097 [0.075-0.121] | 0.129 [0.080-0.253] | 0.063 [0.037-0.153] | 0.409 | 0.571 |
| Chroma_MD (n = 4/5/6) | 0.052 [0.032-0.095] | 0.147 [0.077-0.175] | 0.100 [0.052-0.181] | 0.612 | 0.612 |
| MD (n = 12/11/9) | 0.092 [0.036-0.132] | 0.156 [0.044-0.224] | 0.108 [0.063-0.117] | 0.428 | 0.571 |
| FS (n = 13/12/9) | 0.089 [0.040-0.123] | 0.125 [0.074-0.164] | 0.063 [0.032-0.078] | 0.210 | 0.571 |
| **Trial-to-trial dispersion** | | | | | |
| Chroma (n = 13/12/9) | 0.029 [0.014-0.042] | 0.033 [0.021-0.039] | 0.039 [0.030-0.062] | 0.223 | 0.297 |
| Chroma_MD (n = 4/5/6) | 0.019 [0.017-0.024] | 0.026 [0.020-0.033] | 0.034 [0.032-0.035] | 0.176 | 0.297 |
| MD (n = 12/11/9) | 0.021 [0.015-0.040] | 0.030 [0.023-0.041] | 0.046 [0.025-0.066] | 0.105 | 0.297 |
| FS (n = 13/12/9) | 0.042 [0.028-0.055] | 0.053 [0.042-0.106] | 0.048 [0.037-0.051] | 0.504 | 0.504 |
| **Within-trial Gaze variability** | | | | | |
| Chroma (n = 13/12/9) | 0.054 [0.042-0.079] | 0.092 [0.038-0.144] | 0.123 [0.099-0.147] | 0.053 | 0.106 |
| Chroma_MD (n = 4/5/6) | 0.027 [0.018-0.064] | 0.105 [0.096-0.145] | 0.104 [0.074-0.151] | 0.287 | 0.287 |
| MD (n = 12/11/9) | 0.049 [0.029-0.086] | 0.096 [0.060-0.139] | 0.104 [0.083-0.138] | 0.030 | 0.106 |
| FS (n = 13/12/9) | 0.068 [0.054-0.093] | 0.105 [0.041-0.139] | 0.107 [0.088-0.135] | 0.232 | 0.287 |

**Table S5.** Values show group medians and IQR across participants. Gaze measures are in normalized screen units (screen = -1 to 1). Blinks: 100-400 ms of signal loss in both eyes. Long signal loss > 400 ms. p: Kruskal-wallis test across groups. q: FDR correction across the four conditions per measure. Valid samples were not tested statistically and reported descriptively. Chroma: Isoluminant chromaticity separation, FS: Field size, Chroma_MD: Luminance modulated chromaticity separation, MD: Achromatic luminance modulation, MD_closer: Achromatic luminance modulation closer. PSE = Photosensitive epilepsy patients, HC = Healthy controls, PWE = non-PSE epilepsy patients.

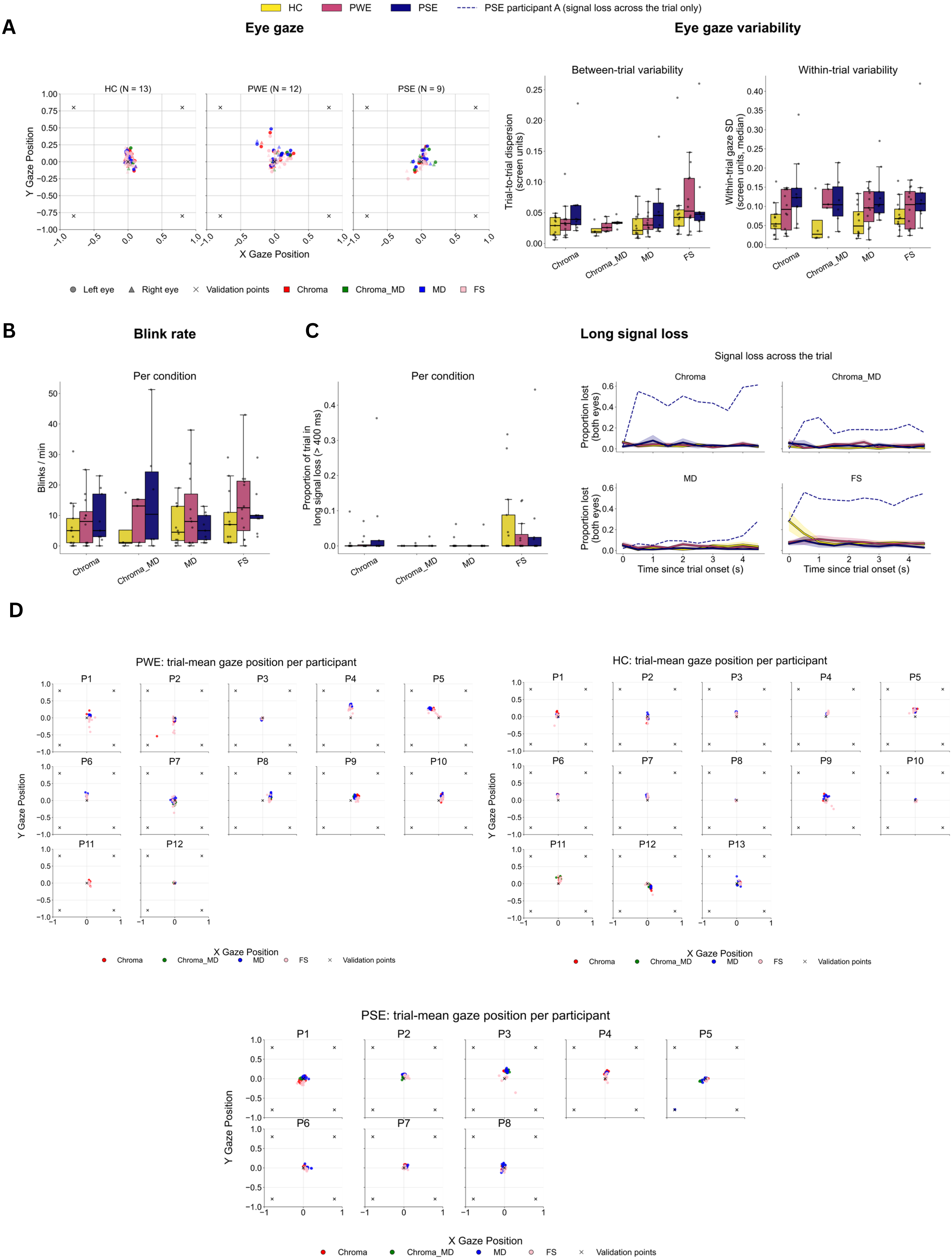

HC
PWE
PSE
PSE participant A (signal loss across the trial only)
A
Eye gaze
HC (N = 13)
PWE (N = 12)
PSE (N = 9)
Y Gaze Position
1.00 0.75 0.50 0.25 0.00 −0.25 −0.50 −0.75 −1.00
X Gaze Position
−1.0 −0.5 0.0 0.5 1.0
−1.0 −0.5 0.0 0.5 1.0
−1.0 −0.5 0.0 0.5 1.0
Left eye
Right eye
Validation points
Chroma
Chroma_MD
MD
FS
Eye gaze variability
Between-trial variability
Trial-to-trial dispersion (screen units)
0.25 0.20 0.15 0.10 0.05 0.00
Chroma Chroma_MD MD FS
Within-trial variability
Within-trial gaze SD (screen units, median)
0.40 0.35 0.30 0.25 0.20 0.15 0.10 0.05 0.00
Chroma Chroma_MD MD FS
B
Blink rate
Per condition
Blinks / min
50 40 30 20 10 0
Chroma Chroma_MD MD FS
C
Long signal loss
Per condition
Proportion of trial in long signal loss (> 400 ms)
0.4 0.3 0.2 0.1 0.0
Chroma Chroma_MD MD FS
Signal loss across the trial
Chroma
Chroma_MD
MD
FS
Proportion lost (both eyes)
0.6 0.4 0.2 0.0
Proportion lost (both eyes)
0.6 0.4 0.2 0.0
Time since trial onset (s)
0 1 2 3 4
Time since trial onset (s)
0 1 2 3 4
D
PWE: trial-mean gaze position per participant
P1 P2 P3 P4 P5
P6 P7 P8 P9 P10
P11 P12
Y Gaze Position
1.0 0.5 0.0 −0.5 −1.0
1.0 0.5 0.0 −0.5 −1.0
1.0 0.5 0.0 −0.5 −1.0
−1 0 1
−1 0 1
X Gaze Position
Chroma
Chroma_MD
MD
FS
Validation points
HC: trial-mean gaze position per participant
P1 P2 P3 P4 P5
P6 P7 P8 P9 P10
P11 P12 P13
Y Gaze Position
1.0 0.5 0.0 −0.5 −1.0
1.0 0.5 0.0 −0.5 −1.0
1.0 0.5 0.0 −0.5 −1.0
−1 0 1
−1 0 1
−1 0 1
X Gaze Position
Chroma
Chroma_MD
MD
FS
Validation points
PSE: trial-mean gaze position per participant
P1 P2 P3 P4 P5
P6 P7 P8
Y Gaze Position
1.0 0.5 0.0 −0.5 −1.0
1.0 0.5 0.0 −0.5 −1.0
−1 0 1
−1 0 1
−1 0 1
X Gaze Position
Chroma
Chroma_MD
MD
FS
Validation points

**Figure S1. Eye tracking analysis: gaze position, gaze variabiltiy and blinks. A. (Left)** Mean gaze position per participant, condition, and eye (circles: left eye, triangles: right eye), averaged across trials and shown separately for each group. Black cross marks the calibration validation points. Gaze positions are in normalized screen units (-1,1). **(Right)** Gaze variability between trials (mean distance of trial mean gaze positions from the participant’s average gaze position) and within trials (median across trials of the within trial gaze standard deviation). **B.** Blink rate (blinks per minute) per condition. **C. (Left)** Proportion of trial time with signal loss longer than a blink (> 400 ms, both eyes). **(Right)** Proportion of signal loss over the course of the trial (0.5s bins), shown as group means ± SEM. One PSE participant (PSE 03), marked with the dashed line, is plotted separately, as their values inflated group average. In all box plots, black lines mark group medians, and whiskers show 1.5 x IQR. Dots represent individual participants. **D.** Trial mean gaze position for each participant, averaged across both eyes. Each dot represents on trial, with black crosses marking validation points.

#### 3. Intermittent photic stimulation - PPR power in all groups

Intermittent photic stimulation (IPS), the diagnostic procedure for PSE, was delivered right after the resting-state recording for all participants. IPS was administered between 1-60 Hz in three eye conditions: (i) eye closure, directed by the study coordinator, (ii) eyes closed (EC) and (iii) eyes open (EO). For the analysis, eye closure trials were split into their EO and EC segments and pooled with the respective EO and EC trials, which were then assessed separately. Power in the 3-4 Hz band, where the PPR occurs, was extracted and baseline-corrected to the respective EO or EC resting-state period. Kruskal-Wallis (Kw) tests showed significant group differences at 10-25 Hz in EO trials and at 8-25 Hz in EC trials (Suppl. Figure 2B). Post-hoc Mann-Whitney U tests showed higher PPR power in PSE patients than in HC and PWE at most of these frequencies, with no differences between HC and PWE. Group average broadband EO power spectral density is shown on Main Figure 1E and the same for EC is shown on Suppl. Figure 2A. The findings are summarized in Suppl. Figure 2B and Suppl. Table 6.

**Table S6. Kruskal-wallis and Mann-Whitney U PPR power comparisons between groups. Eyes open and eyes closed under IPS stimulation.**

| EO Trial | Kw H | Kw p | p PSE vs. HC | p PSE vs. PWE | p HC vs. PWE | q PSE vs. HC | q PSE vs. PWE | q HC vs. PWE |
|---|---|---|---|---|---|---|---|---|
| 2Hz | 0.256 | 0.880 | | | | | | |
| 8Hz | 5.44 | 0.066 | | | | | | |
| 10Hz | 8.533 | 0.014 | 0.012 | 0.013 | 0.939 | 0.01999 | 0.01999 | 0.9385 |
| 15Hz | 10.57 | 0.005 | 0.004 | 0.008 | 0.898 | 0.01166 | 0.01251 | 0.8977 |
| 18Hz | 6.324 | 0.042 | 0.037 | 0.026 | 0.979 | 0.05586 | 0.05586 | 0.9795 |
| 20Hz | 12.04 | 0.002 | 0.002 | 0.004 | 0.0625 | 0.006397 | 0.006397 | 0.6251 |
| 25Hz | 8.477 | 0.014 | 0.008 | 0.041 | 0.0292 | 0.02453 | 0.06207 | 0.2917 |
| 40Hz | 0.262 | 0.877 | | | | | | |
| 50Hz | 3.992 | 0.136 | | | | | | |
| 60Hz | 6.014 | 0.049 | 0.456 | 0.040 | 0.042 | 0.4558 | 0.06328 | 0.06328 |

| EC Trial | Kw H | Kw p | p PSE vs. HC | p PSE vs. PWE | p HC vs. PWE | q PSE vs. HC | q PSE vs. PWE | q HC vs. PWE |
|---|---|---|---|---|---|---|---|---|
| 2Hz | 5.274 | 0.072 | | | | | | |
| 8Hz | 13.11 | 0.001 | 0.002 | 0.003 | 0.425 | 0.003807 | 0.003807 | 0.4253 |
| 10Hz | 11.83 | 0.003 | 0.002 | 0.006 | 0.487 | 0.007267 | 0.009026 | 0.4875 |
| 15Hz | 13.27 | 0.001 | 0.002 | 0.002 | 1.000 | 0.002789 | 0.002789 | 1.000 |
| 18Hz | 13.7 | 0.001 | 0.001 | 0.003 | 0.396 | 0.003271 | 0.004418 | 0.3961 |
| 20Hz | 12.09 | 0.002 | 0.003 | 0.004 | 0.396 | 0.006397 | 0.006397 | 0.3961 |
| 25Hz | 17.85 | <0.001 | <0.001 | <0.001 | 0.565 | 0.000508 | 0.001168 | 0.5654 |
| 40Hz | 3.593 | 0.166 | | | | | | |
| 50Hz | 1.005 | 0.605 | | | | | | |
| 60Hz | 1.925 | 0.382 | | | | | | |

**Table S6.** Comparing PPR power in response to IPS with eyes closed (EC) and eyes open (EO) separately, between groups. Kruskal-wallis is used for omnibus test followed by post hoc Mann-Whitney U test. Both raw and FDR corrected (q) p values are reported. PSE = Photosensitive epilepsy patients, HC = Healthy controls, PWE = non-PSE epilepsy patients.

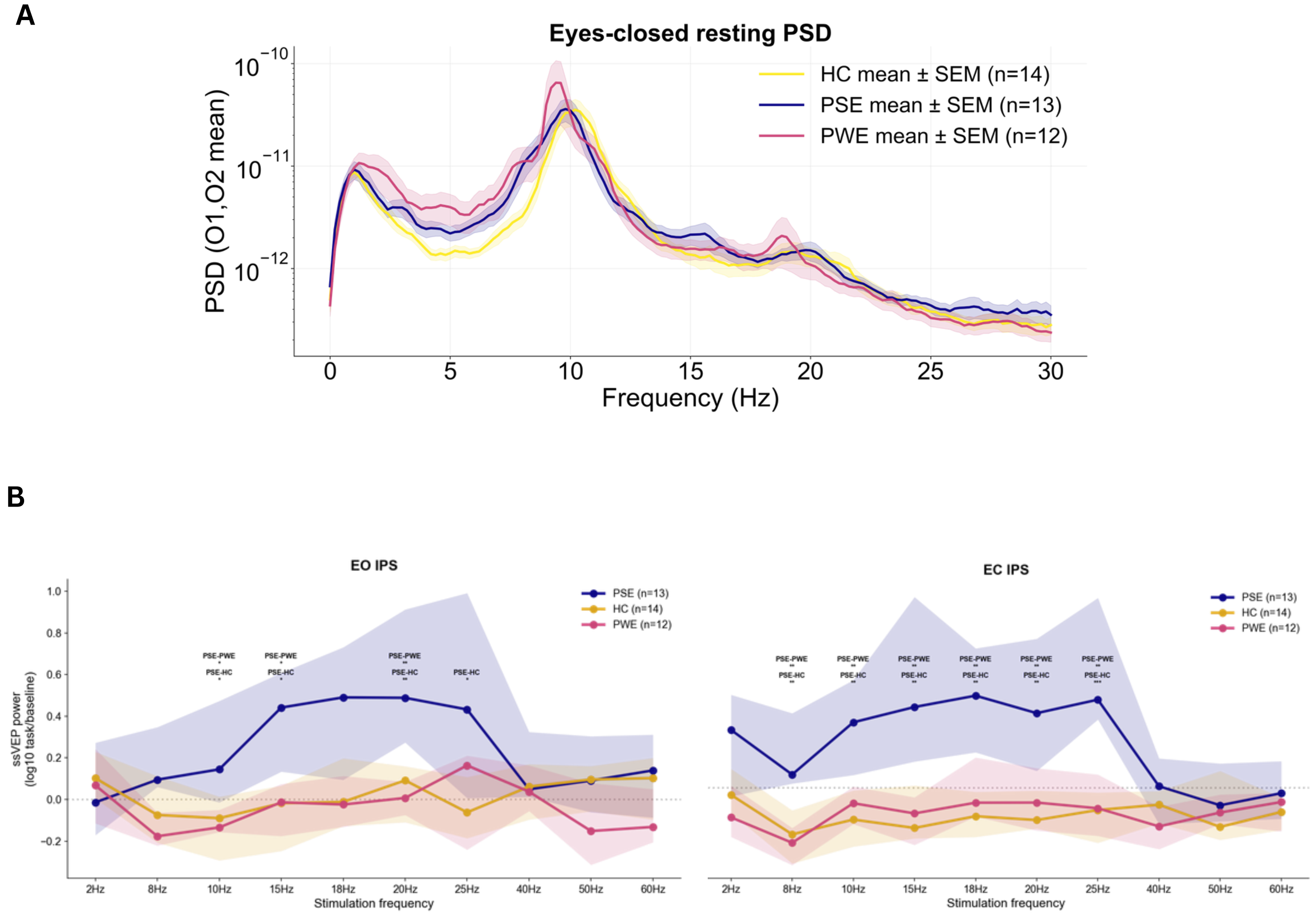


**Figure S2. Eyes closed resting state power spectral density & Photoparoxysmal response power during intermittent photic stimulation. A.** Group average power spectral densities (PSD) at occipital electrodes (O1, O2 averaged) of eyes closed (EC) resting state are shown. Standard error of the mean marked as the shaded area. **B.** The plot shows the photoparoxysmal response (PPR) power at occipital electrodes (O1, O2 averaged) in the 3-4 Hz band, baseline corrected to the 3-4 Hz band power of the eyes open (EO) resting state (log10(task/baseline)). Median group PPR power is plotted across the stimulation frequencies of the intermittent photic stimulation (IPS), with shaded areas indicating the interquartile range (IQR). Group sizes are given in the legend. Significant group differences are marked with stars above the corresponding frequency, together with the groups between which they occured. FDR corrected * $p < .05$, ** $p < .01$, *** $p < .001$.

### 6. Stimulus luminance measurements & characteristics

The Sony OLED A95L is designed to be energy efficient employing automated brightness dimming (ABL). As a result, a luminance that can be maintained for a small stimulus may not be maintainable at a larger size, i.e. a small, high-luminance disk will drop in luminance once its size is increased. Maintaining the same luminance was important, since size was the only variable we aimed to vary one of our conditions (from 0.9° to 30°). At the same time, the stimuli needed a luminance high enough to potentially trigger a photoparoxysmal response (PPR). We therefore conducted a series of measurements in which, over six consecutive recordings, we measured the luminance ($cd/m^2$) of the disk from the smallest to the largest size at a range of luminance values. The goal was to identify the highest luminance the screen can produce without dropping as disk size increases. Suppl. Figure 3A shows examples of luminance levels that were maintained across sizes and the chosen luminance value, i.e. the highest luminance maintained across all field sizes (in red rectangle). As the bottom right figure illustrates, the next measured luminance level started to drop at larger field sizes. Importantly, the background of the screen was black. This leaves more brightness available for the stimuli, since the screen does not need to power any other pixels.

Another energy-saving characteristic of the ABL is that it dims brightness over time. We therefore conducted a second set of measurements in which the stimuli were measured at the intended luminance and against the intended background luminance (as described above, the background affects how much brightness is available for the stimuli). We measured both the background (where it was not black) and the stimulus luminance over six consecutive recordings to confirm that the chosen luminance values did not dim over time. For the field size condition, this is already illustrated in Suppl. Figure 3A, where values of six recordings showed no dimming (plot in brackets). Suppl. Figure 3B shows the corresponding background and stimulus luminance for the achromatic luminance modulation depth condition (top row) and the average of six recordings for the chromaticity separation condition (bottom row). Across recordings, these also showed no considerable dimming over time. In the achromatic luminance modulation depth condition, the background varied slightly, between ~182 and 192 $cd/m^2$ (Suppl. Figure 3B, top). When the stimulus was dimmer, the background reached a slightly higher luminance than when the stimulus was brighter, but this difference was negligible. Stimulus luminance was maintained across all six recordings. Similarly, for chromatic stimuli, the background remained at 100 $cd/m^2$, and the luminance of the colors varied only minimally, between 94 and 102 $cd/m^2$ (Suppl. Figure 3B bottom).

Stimulus luminance was measured with a SpectraScan spectroradiometer (PR-730), which measures the photometric and colorimetric properties of light sources. Further information on the exact RGB values and u'v' coordinates of the chromatic stimuli can be found Suppl. Tables 7 and 8. Stimulus sizes in the field size condition, in degrees and the corresponding steradians, are given in Suppl. Table 9.

**Table S7. Isoluminant chromaticity separation condition, RGB values and measured CIE 1976 u'v' chromaticities of all stimuli**

| *Level* | *Pair* | *Color* | *RGB (0-1)* | $u'$ | $v'$ | *Separation* ($\Delta u'v'$) |
|---|---|---|---|---|---|---|
| Small | B-G | 1 | (0.0000, 0.5149, 0.8465) | 0.153 | 0.318 | 0.030 |
| | | 2 | (0.0000, 0.5280, 0.7795) | 0.1497 | 0.3479 | |
| Small | R-G | 1 | (0.7584, 0.4218, 0.0000) | 0.3248 | 0.5403 | 0.021 |
| | | 2 | (0.7232, 0.4492, 0.0000) | 0.3034 | 0.5423 | |
| Small | R-B | 1 | (0.8543, 0.0039, 0.7476) | 0.3298 | 0.3430 | 0.034 |
| | | 2 | (0.8365, 0.0048, 0.8148) | 0.3094 | 0.3155 | |
| Medium | B-G | 1 | (0.0000, 0.4933, 1.0000) | 0.1597 | 0.2673 | 0.162 |
| | | 2 | (0.0000, 0.5457, 0.5929) | 0.1387 | 0.4283 | |
| Medium | R-G | 1 | (0.8517, 0.3453, 0.0000) | 0.3909 | 0.5323 | 0.159 |
| | | 2 | (0.5936, 0.5029, 0.0000) | 0.2334 | 0.5514 | |
| Medium | R-B | 1 | (0.9005, 0.0021, 0.5803) | 0.3850 | 0.4137 | 0.207 |
| | | 2 | (0.7612, 0.0078, 1.0000) | 0.2589 | 0.2495 | |
| Large | B-G | 1 | (0.0000, 0.4585, 1.0000) | 0.1629 | 0.2514 | 0.299 |
| | | 2 | (0.0000, 0.5758, 0.2680) | 0.1226 | 0.5476 | |
| Large | R-G | 1 | (0.9299, 0.1515, 0.0000) | 0.4632 | 0.5240 | 0.328 |
| | | 2 | (0.2808, 0.5532, 0.0000) | 0.1372 | 0.5634 | |
| Large | R-B | 1 | (0.9141, 0.0002, 0.2510) | 0.4577 | 0.5099 | 0.327 |
| | | 2 | (0.7634, 0.0471, 1.0000) | 0.2599 | 0.2492 | |
| Primary | B-G | 1 | (0.0000, 0.4619, 1.0000) | 0.1614 | 0.2501 | 0.318 |
| | | 2 | (0.0000, 0.5695, 0.0000) | 0.1206 | 0.5656 | |
| Primary | R-G | 1 | (0.9400, 0.0000, 0.0000) | 0.4691 | 0.5230 | 0.351 |
| | | 2 | (0.0000, 0.5682, 0.0000) | 0.1203 | 0.5656 | |
| Primary | R-B | 1 | (0.9400, 0.0000, 0.0000) | 0.4695 | 0.5232 | 0.412 |
| | | 2 | (0.0000, 0.4619, 1.0000) | 0.1618 | 0.2498 | |

**Table S7:** Color pairs were presented at 100 $cd/m^2$ (isoluminant) as a disk of 16.02° diameter on a grey background of 100 $cd/m^2$. The listed RGB values are those sent to the display (Sony A95L, SDR). u'v' values were measured with a spectroradiometer. Separation is the Euclidean distance between the two colors in the CIE 1976 u'v' diagram.

**Table S8. Luminance modulated chromaticity separation condition, RGB values and measured CIE 1976 u'v' chromaticities of all stimuli**

| *Level* | *Pair* | *Luminance ($cd/m^2$)* | *Color* | *RGB (0-1)* | *Measured luminance ($cd/m^2$)* | *u'* | *v'* | *Separation (Δu'v')* | *% of isoluminant* |
|---|---|---|---|---|---|---|---|---|---|
| Medium | R-G | 120/80 | 1 | (0.9048, 0.3688, 0.0000) | 122.1 | 0.3886 | 0.5326 | 0.154 | 97% |
| | | | 2 | (0.5433, 0.4597, 0.0000) | 79.9 | 0.2353 | 0.5511 | | |
| Medium | G-R | 120/80 | 1 | (0.7810, 0.3141, 0.0000) | 82.1 | 0.3936 | 0.5325 | 0.162 | 102% |
| | | | 2 | (0.6333, 0.5370, 0.0000) | 122.3 | 0.2328 | 0.5515 | | |
| Medium | R-B | 120/80 | 1 | (0.9717, 0.0025, 0.6276) | 122.0 | 0.3845 | 0.4125 | 0.208 | 100% |
| | | | 2 | (0.7024, 0.0065, 0.9260) | 80.1 | 0.2588 | 0.2473 | | |
| Large | R-G | 120/80 | 1 | (1.0000, 0.2036, 0.0000) | 122.9 | 0.4549 | 0.5248 | 0.320 | 98% |
| | | | 2 | (0.2622, 0.5194, 0.0000) | 79.7 | 0.1368 | 0.5631 | | |
| Large | G-R | 120/80 | 1 | (0.8574, 0.1363, 0.0000) | 80.7 | 0.4658 | 0.5242 | 0.332 | 101% |
| | | | 2 | (0.3106, 0.6072, 0.0000) | 122.8 | 0.1366 | 0.5642 | | |
| Large | R-B | 120/80 | 1 | (1.0000, 0.0006, 0.4412) | 122.2 | 0.4319 | 0.4748 | 0.317 | 97% |
| | | | 2 | (0.6688, 0.0354, 1.0000) | 81.2 | 0.2405 | 0.2223 | | |
| Medium | R-G | 140/60 | 1 | (0.9536, 0.3903, 0.0000) | 140.2 | 0.3849 | 0.5327 | 0.148 | 93% |
| | | | 2 | (0.4926, 0.4160, 0.0000) | 61.3 | 0.2383 | 0.5510 | | |
| Medium | G-R | 140/60 | 1 | (0.6991, 0.2780, 0.0000) | 60.5 | 0.3939 | 0.5316 | 0.161 | 102% |
| | | | 2 | (0.6711, 0.5696, 0.0000) | 142.5 | 0.2337 | 0.5516 | | |
| Medium | R-B | 140/60 | 1 | (1.0000, 0.0044, 0.8017) | 141.7 | 0.3467 | 0.3637 | 0.148 | 71% |
| | | | 2 | (0.6316, 0.0051, 0.8344) | 61.5 | 0.2577 | 0.2458 | | |
| Large | R-G | 140/60 | 1 | (1.0000, 0.3305, 0.0000) | 141.3 | 0.4168 | 0.5295 | 0.284 | 87% |
| | | | 2 | (0.2351, 0.4704, 0.0000) | 61.2 | 0.1349 | 0.5637 | | |
| Large | G-R | 140/60 | 1 | (0.7817, 0.1204, 0.0000) | 62.5 | 0.4674 | 0.5227 | 0.331 | 101% |
| | | | 2 | (0.3304, 0.6430, 0.0000) | 143.0 | 0.1390* | 0.5629* | | |

**Table S8.** Color pairs were presented at 100 $cd/m^2$ (isoluminant) as a disk of 16.02° diameter on a grey background of 100 $cd/m^2$. The listed RGB values are those sent to the display (Sony A95L, SDR). $u'v'$ values were measured with a spectroradiometer. Separation is the Euclidean distance between the two colors in the CIE 1976 $u'v'$ diagram.

**Table S9. Size of the stimuli in the field size condition**

| *Diameter (degrees)* | *10 deg field (sr)* |
| --- | --- |
| **0.954** | 0.000218 |
| **1.952** | 0.000912 |
| **2.992** | 0.002142 |
| **4.082** | 0.003986 |
| **5.222** | 0.006523 |
| **7.674** | 0.014084 |
| **10.448** | 0.023910 |
| **12.734** | 0.023910 |
| **16.214** | 0.023910 |
| **20.29** | 0.023910 |
| **25.23** | 0.023910 |
| **30.40** | 0.023910 |

**Table S9.** Field size condition disk sizes in degrees (diameter, viewing from 150 cm) and in steradians (sr) which is a measure of solid angle. The sr is the unit of solid angle. It describes how much of the visual field an object covers as seen from the eye, independent of viewing distance. The column 10° field gives a solid angle of the part of each disk that falls within the central 10° of the visual field, following the Web Content Accessibility Guidelines (WCAG). WCAG defines their flash thresholds as an area of 0.006sr (approx. 25%) within 10° visual field. Disks with a diameter of 10.448° or larger therefore all fill this field completely (0.0239 sr).

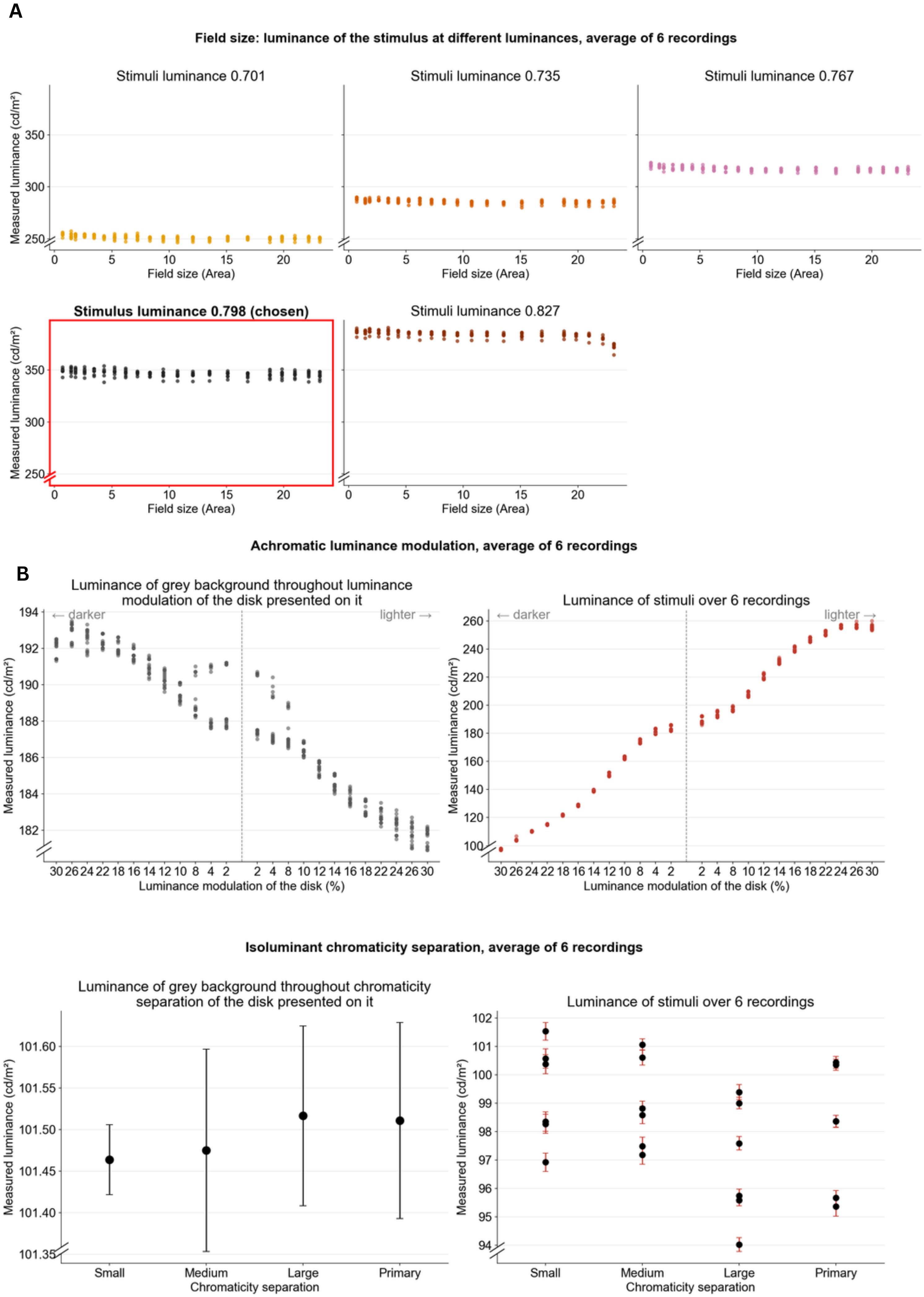

A
Field size: luminance of the stimulus at different luminances, average of 6 recordings
Stimuli luminance 0.701
Measured luminance (cd/m²)
350
300
250
0 5 10 15 20
Field size (Area)
Stimuli luminance 0.735
0 5 10 15 20
Field size (Area)
Stimuli luminance 0.767
0 5 10 15 20
Field size (Area)
Stimulus luminance 0.798 (chosen)
Measured luminance (cd/m²)
350
300
250
0 5 10 15 20
Field size (Area)
Stimuli luminance 0.827
0 5 10 15 20
Field size (Area)
Achromatic luminance modulation, average of 6 recordings
B
Luminance of grey background throughout luminance modulation of the disk presented on it
← darker
lighter →
Measured luminance (cd/m²)
194
192
190
188
186
184
182
30 26 24 22 18 16 14 12 10 8 4 2 2 4 8 10 12 14 16 18 22 24 26 30
Luminance modulation of the disk (%)
Luminance of stimuli over 6 recordings
← darker
lighter →
Measured luminance (cd/m²)
260
240
220
200
180
160
140
120
100
30 26 24 22 18 16 14 12 10 8 4 2 2 4 8 10 12 14 16 18 22 24 26 30
Luminance modulation of the disk (%)
Isoluminant chromaticity separation, average of 6 recordings
Luminance of grey background throughout chromaticity separation of the disk presented on it
Measured luminance (cd/m²)
101.60
101.55
101.50
101.45
101.40
101.35
Small Medium Large Primary
Chromaticity separation
Luminance of stimuli over 6 recordings
Measured luminance (cd/m²)
102
101
100
99
98
97
96
95
94
Small Medium Large Primary
Chromaticity separation

**Figure S3. Luminance measurements of the OLED screen (Sony A95L). A.** The plot shows screen luminance across the 12 trials of increasing field size, measured over 6 recordings. For each trial all 6 recordings are plotted as individual dots. The red box marks the luminance level chosen for the experiment. **B. (Top)** Luminance of the background **(left)** and the stimuli **(right)** in the achromatic luminance modulation depth condition are shown, measured over 6 recordings. For each trial all 6 recordings are plotted. The disks were modulated in luminance, the direction of modulation is marked in grey on the top of the plot. **(Bottom)** The plot shows the luminance in the isoluminant chromaticity condition, showing **(left)** the background luminance measured while stimuli were presented on it, **(right)** and the stimulus luminance. Mean and standard deviation across the 6 recordings are shown. Broken axes (tilted horizontal lines) indicate that the y axis does not start from 0.

#### 7. Comparing first and second round baseline activity and responses to the IPS

Adding two new conditions, luminance-modulated chromaticity separation and achromatic luminance modulation at a larger field size, to the existing three conditions, meant that five PSE patients were tested a second time. Since responses to the new conditions were compared with those from the first session, we examined whether baseline activity (resting-state power spectral density, PSD) and responses to IPS differed between the two sessions. Given the small sample, these comparisons are reported descriptively. For each patient and recording, mean resting-state power was computed in delta (1-4 Hz), theta (4-8 Hz), alpha (8-12 Hz) and beta (13-30 Hz) bands across 0-30 Hz (mean of O1/O2 electrodes), and compared between sessions using two-sided Wilcoxon signed-rank tests on $\log_{10}$ power, with FDR correction across bands. Delta and theta power were higher in the second session in four of five patients (median within-patient ratio 1.74 and 1.56, respectively; rank-biserial $r = 0.87$ for both), whereas alpha and beta power showed no consistent change (Suppl. Table 10). No comparison reached significance (all $p \geq 0.31$). Suppl. Figure 4 shows the raw PSD for each session, with the average PSD of each connected between sessions, for EO (top row) and EC (bottom row). Differences in resting (baseline) power are accounted for by baseline correction applied in the main analyses. Suppl. Figure 5 shows 3-4 Hz PPR power in response to IPS per stimulation frequency for EO (left) and EC (right). PPR power was lower in the second session in the three of four patients for EO IPS (median difference -0.23, log10 untis; rank-biserial $r = -0.40$) and in four of five patients for EC IPS (median difference -0.22; $r = -0.73$). One patient (PSE 03) showed an increase in both conditions. PSE 04 agreed to EC IPS only in the second session, so no EO comparison is available for this patient. Differences were not significant (Wilcoxon signed-rank, $p \geq 0.38$), which was expected given the sample size.

**Table S10. EO and EC resting state differences between first and second round**

| *Band* | *Median first* | *Median second* | *W* | *p* | *r_rb* | *q* |
|---|---|---|---|---|---|---|
| **EO** | | | | | | |
| Delta (1-4 Hz) | 2.45e-12 | 4.83e-12 | 1.0 | 0.125 | +0.87 | 0.312 |
| Theta (4-8 Hz) | 1.18e-12 | 1.39e-12 | 1.0 | 0.125 | +0.87 | 0.312 |
| Alpha (8-12 Hz) | 1.51e-12 | 1.6e-12 | 7.0 | 1.000 | +0.07 | 1.000 |
| Beta (13-30 Hz) | 3.85e-13 | 6.08e-13 | 7.0 | 1.000 | -0.07 | 1.000 |
| Broadband (0-30 Hz) | 1.4e-12 | 1.64e-12 | 5.0 | 0.625 | +0.33 | 1.000 |
| **EC** | | | | | | |
| Delta (1-4 Hz) | 2.09e-12 | 3.93e-12 | 2.0 | .188 | +0.73 | .547 |
| Theta (4-8 Hz) | 1.26e-12 | 1.76e-12 | 6.0 | .812 | +0.20 | .812 |
| Alpha (8-12 Hz) | 8.9e-12 | 1.29e-11 | 3.0 | .312 | +0.60 | .547 |
| Beta (13-30 Hz) | 9.13e-13 | 9.54e-13 | 4.0 | .438 | +0.47 | .547 |
| Broadband (0-30 Hz) | 2.01e-12 | 3.31e-12 | 4.0 | .438 | +0.47 | .547 |

**Table S10.** Comparing EO and EC resting state activity in narrow bands and broadband between first and second round recordings for those five patients affected.

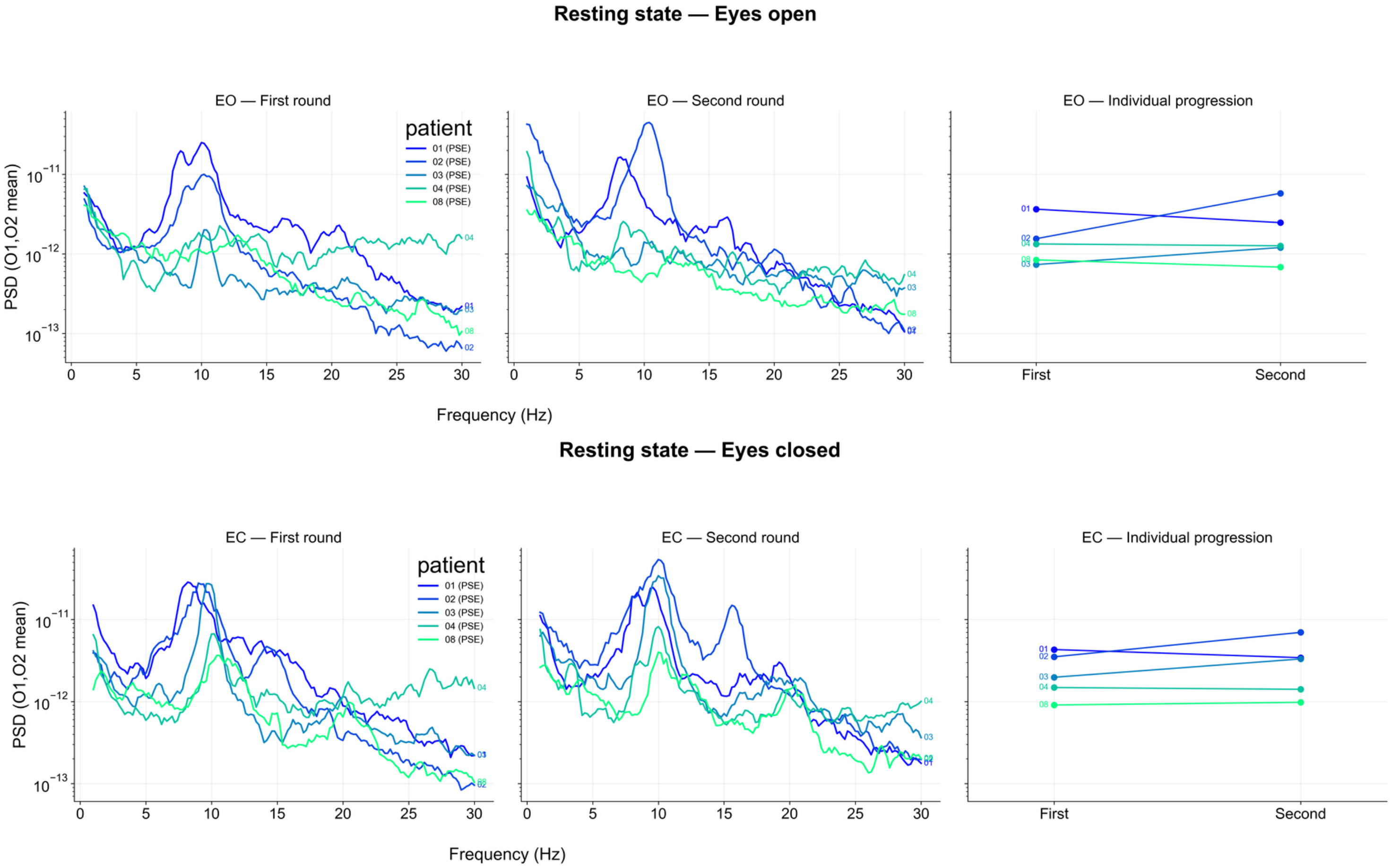


**Figure S4. First and second stimulation sessions in five PSE patients, resting state. (Left)** Resting state power spectral densities (PSD) at occipital electrodes (O1, O2 averaged) with eyes open (EO, **top**), and eyes closed (EC, **bottom**) shown for five PSE patients over 0-30 Hz. **(Right)** Mean broadband (0-30 Hz) power per patient in the first and second session. The connecting line shows individual change. Each patient is shown as a distinct color, consistent across panels and PSDs are plotted on a logarithmic scale.

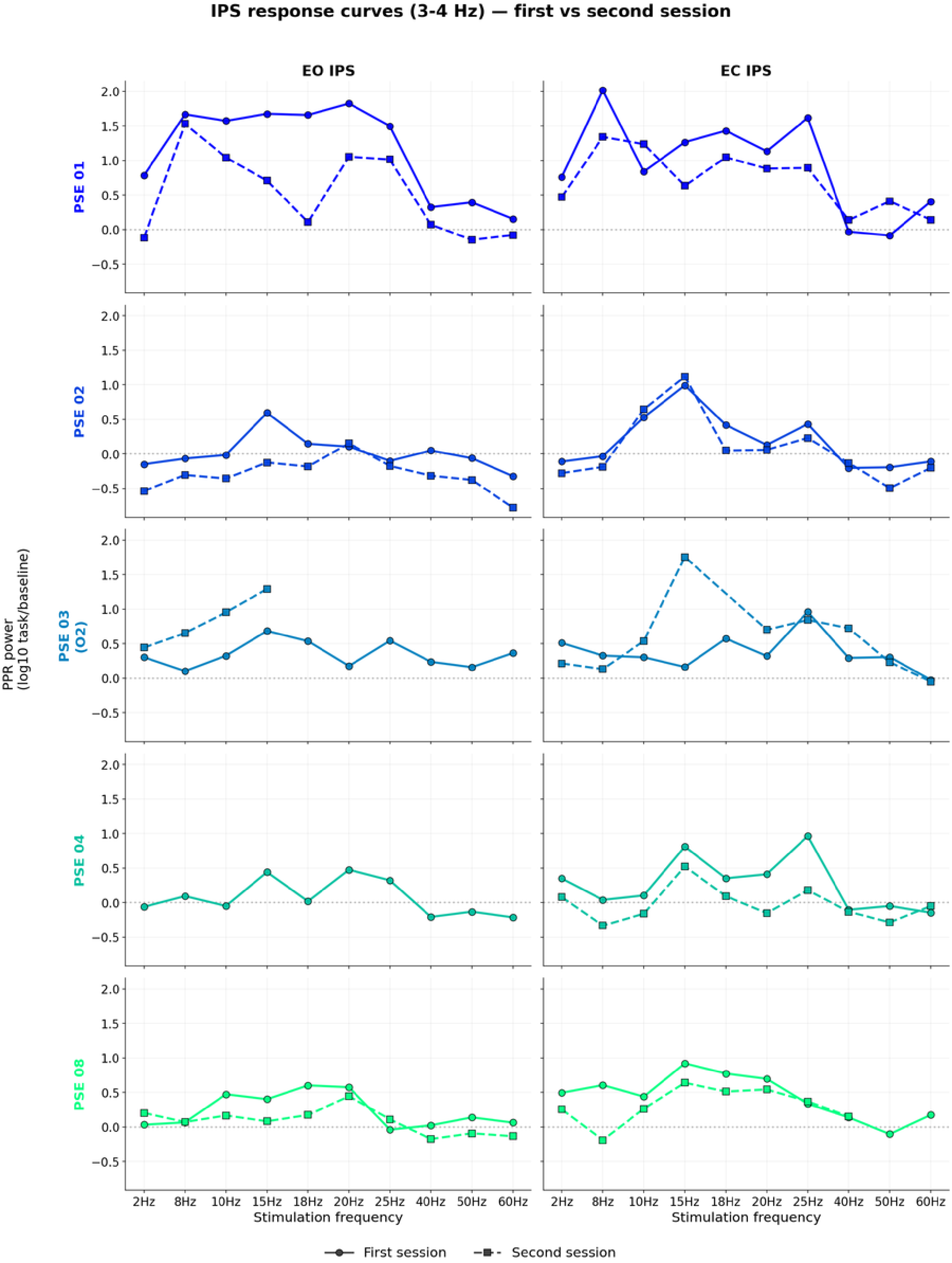

IPS response curves (3-4 Hz) — first vs second session
EO IPS
EC IPS
PPR power
(log10 task/baseline)
PSE 01
2.0
1.5
1.0
0.5
0.0
−0.5
PSE 02
2.0
1.5
1.0
0.5
0.0
−0.5
PSE 03
(O2)
2.0
1.5
1.0
0.5
0.0
−0.5
PSE 04
2.0
1.5
1.0
0.5
0.0
−0.5
PSE 08
2.0
1.5
1.0
0.5
0.0
−0.5
2Hz 8Hz 10Hz 15Hz 18Hz 20Hz 25Hz 40Hz 50Hz 60Hz
Stimulation frequency
2Hz 8Hz 10Hz 15Hz 18Hz 20Hz 25Hz 40Hz 50Hz 60Hz
Stimulation frequency
First session
Second session

**Figure S5. First and second stimulation sessions in five PSE patients, IPS.** Baseline corrected PPR band (3-4 Hz) responses to IPS per patient are shown. IPS with eyes open **(left)** and with eyes closed **(right)**. Solid lines mark the first and dotted line mark the second session. Each patient is shown as a distinct color, consistent across panels and PSDs are plotted on a logarithmic scale.

### 8. Trials rejected from main analysis

**Table 11. Rejected trials**

| Participant | Condition | Rejected Trial |
| --- | --- | --- |
| **02 PSE** | Achromatic luminance modulation closer | 26% |
| | Luminance modulated chromaticity separation | Medium G-R 120-80 |
| **03 PSE** | Field size | 20d |
| | Field size | 25d |
| | Field size | 30d |
| **04 PSE** | Field size | 1.95d |
| | Isoluminant chromaticity separation | Small R-G |
| **08 PWE** | Field size | 25d |
| | Achromatic luminance modulation | 20% |
| | Field size | 1.95d |
| | Isoluminant chromaticity separation | Medium R-B |
| **09 PSE** | Isoluminant chromaticity separation | Small R-G |
| **12 PSE** | Isoluminant chromaticity separation | Small R-B |
| **12 PWE** | Achromatic luminance modulation | 2% |
| | Achromatic luminance modulation increased size | 16% |
| **13 HC** | Isoluminant chromaticity separation | Large R-G |
| **13 PSE** | Achromatic luminance modulation | 12% |
| | Achromatic luminance modulation closer | 1% |
| **14 HC** | Achromatic luminance modulation closer | 24% |
| | Field size | 20d |

**Table 11.** Trials rejected due to artifacts present. The patient ID, condition and exact trial rejected is reported.
